# Determinants of quality of life in patients with well-controlled epilepsy: disutilities of antiseizure medications versus seizures

**DOI:** 10.64898/2026.12.09.26370076

**Authors:** Amy S Kim, Shivam Diora, Genevieve Rudy, Aisha Khan, Robert Cashman, Charlotte E Ryan, Mollie Meador, Aasma Hossain, Jocelyn Ra, Omid Tabatabaee, Aaron Kuang, Michele Soltsov, Max Kuster, Nathalie Mejia, Daniel Mysliwiec, James F Burke, Ingrid Daey Ouwens, Roland Thijs, Colin A Ellis, Palak S Patel, Susanna S O’Kula, Michael Rubyan, David W Hutton, Samuel W Terman

## Abstract

**Objective:** Antiseizure medications (ASMs) have pros and cons. Following a prolonged period of seizure-freedom, low-risk patients may consider discontinuing ASMs to reduce treatment burden. Rational decision-making requires weighing the magnitude of risks and benefits. We measured the impact of seizures versus ASMs on quality of life and how this varied across patients.

**Methods:** We surveyed patients with epilepsy (or caregivers) who were 18+ years old and 1+ year seizure free. We measured the impact on quality of life by administering four time trade-off questions, one for each combination of +/- occasional seizures with driving restrictions and +/- ASMs. We asked: “How many years in perfect health would be equal to 10 years in this health state?” Responses could range from 0 (worst possible) to 10 (best possible). Analyses included generalized linear models with log link.

**Results:** There were 336 respondents. The median patient age was 42 (interquartile range [IQR] 29-61), the median years seizure-free was 3.3 (2.0-7.1), and 181 (54%) females. Median (IQR) responses were: 10.0 (IQR 9.0-10.0) for the state with neither seizures nor ASMs, 10.0 (IQR 8.0-10.0) for only ASMs, 7.0 (IQR 5.0-9.0) for only seizures, and 5.0 (IQR 3.0-8.0) for both seizures and ASMs. Seizures reduced mean responses by 2.9 years (95% confidence interval [CI] 2.6-3.1). ASMs reduced mean responses and 0.4 years (95% CI 0.3-0.5). Considerable variation existed (ASM effects ranged from -10.0 to +10.0: seizure effects ranged from -10.0 to +7.0). Older age and desire to maximize medical care were associated with less ASM-related detriment to quality of life (p<0.05). The strongest predictors of seizure-related detriment were differences between survey sites (p<0.05).

**Significance:** Seizures were rated worse than ASMs, though considerable heterogeneity existed. These results will inform future decision analytic modeling quantifying the benefit or harm of deprescribing in different populations.

**Key points:** • Seizures impacted quality of life more than antiseizure medications (ASMs).

• Seizures predicted far greater effects compared to any other patient characteristic.

• However, considerable heterogeneity existed, with a minority experiencing considerable effects from ASMs.

• Older age and desire to maximize medical therapy predicted more favorable ASM effects.

• This work will enable future decision-analytic Markov simulation modeling to evaluate net-benefit of ASM deprescribing strategies.

## 1. Introduction

Two-thirds of patients with epilepsy taking ASMs experience seizure freedom.^1^ However, side effects are common and reduce quality of life (QOL).^2^ Guidelines therefore suggest individualized discussions regarding possibly discontinuing ASMs after a seizure-free period.^3^

It remains unclear which patients benefit from deprescribing and how patients weigh risks against benefits. Interviews highlight that while many patients express concern about impacts of seizure recurrence, others express considerable burden from taking ASMs.^4,5^ However, qualitative data do not quantify how strongly a given patient values seizure reduction versus side effect reduction. One randomized trial^6^ found no mean effect on QOL from discontinuation. However, such data did not quantify how the effects of discontinuation on QOL change across patient types, and trials enroll static populations following a single intervention policy.

We need to understand how different ASM discontinuation policies affect QOL when applied to different populations. Decision analytic modeling could address this gap, by simulating patients through different treatment strategies, summing total QOL as patients transition between probabilistic health states.^7^ While prior simulations in seizures/epilepsy have assumed preference distributions,^8–10^ simulations are only as valid as their underlying assumptions. Models require real-world estimates of the **<u>“utility”</u>** (i.e., the value, worth, or QOL) of relevant states that patients can transition between. While literature informs utilities in patients with epilepsy,^11^ many studies either did not specifically study seizure-free patients with modern mixtures of ASMs, or else relied upon between-person comparisons rather than within-person comparisons to calculate **<u>“disutilities”</u>** (the degree to which ASMs and/or seizures detract from QOL) risking confounding.

More broadly, while studies have evaluated predictors of QOL for patients with epilepsy,^12^ and side effects are known to have a significant impact on QOL for currently seizure-free patients,^13^ we lack a detailed understanding of how ASM and seizure disutilities vary across patients in this population.

We measured distributions and predictors of health state utilities in currently seizure-free adults with epilepsy. This described how patients feel that ASMs or seizures detract from QOL, according to a wide array of measured biopsychosocial factors.

## 2. Materials and Methods

### 2.1. Study design

We conducted a one-time survey.

### 2.2. Participants and recruitment

We screened electronic medical records (EMRs) of outpatient visits for epilepsy. Patients were 18+ years old and seizure-free 1+ years. Guidelines have considered ASM discontinuation after two years of seizure freedom.^14^ However, any specific duration is arbitrary, and a key objective of our future decision analysis will be to test whether an optimal cutoff exists. To achieve that future objective, we collected information on patients who were both less than and also more than two years seizure-free.

We recruited from four US centers: John F. Kennedy University, State University of New York Downstate, University of Michigan, and University of Pennsylvania. We also recruited from a fifth European center for cross-cultural comparisons: Stichting Epilepsie Instellingen Nederland (Epilepsy Institute of the Netherlands). We encouraged patients to respond for themselves, but if patients were cognitively impaired, caregivers could respond on the patients’ behalf, as we believe such omission would have left out a critical segment of the population. We attempted two initial telephone calls, then emailed if no response. Surveys spanned 2/2025 to 4/2026. The goal sample size was >300, calculated for >80% power to detect subgroup interactions (between age and seizure effects) for a separate component of this larger survey (Appendix). Surveys were conducted mostly via audiovideo teleconference, or else less frequently in person (Penn) or else on paper (SEIN) or phone (UM, SUNY).

### 2.3. Survey instrument

We measured utilities via time trade-off (TTO) questions.^15^ TTO is an established method in health economics research to rate the value of health states^16^ and has been used repeatedly in epilepsy contexts.^17–20^ Some other techniques (e.g., discrete choice experiments^21^) have respondents tradeoff individual components of a decision. However, our goal was to have respondents rate health states as a whole incorporating all their potential pros and cons (e.g., cost, side effects, seizure reduction, driving considerations^22^). Thus, TTO is an applicable technique to accomplish this goal because it distills health states into a whole with a common denominator. Respondents rated four health states, one for each 2x2 combination of life ± seizures and ± ASMs. We asked how many years of life in perfect health would seem about equal as 10 years of life in each health state (Supplemental Figure 1). The idea is that a shorter amount of life in better health may be seen as about the same worth as a longer amount of life in worse health. How much shorter informs how severe the respondent perceives a given imperfect state of health to be. Each respondent thus valued each of the four health states between 0 (worst, bad as immediate death) to 10 (best, good as perfect health).

Seizure states were described as having occasional seizures and being unable to drive. Non-ASM states included an initial 3-month driving restriction because clinicians often advise temporary caution when coming off an ASM. In all states, respondents were instructed to incorporate all other current health problems, if any. If the patient had difficulty answering, we used established thresholding techniques, going back and forth between higher or lower response until equipoise.^23^

Beforehand, we piloted these questions with ten patients from a previous study.^4^ Iterations involved clarifying instructions, streamlining formatting, and having a study team member present to explain questions and screen share in real-time to step respondents through the complex task. The interviewer was blinded to the patient’s clinical data to reduce bias.

### 2.4. Additional variables

Electronic medical record (EMR) information to predict participation and responses included:

**1.** Demographics: age, sex, race, ethnicity, Charlson comorbidity index.^24^ The Charlson index includes 19 multiorgan conditions, with a weighted score ranging from 0 (no comorbidities) to 37 (every maximal comorbidity).
**2.** Seizure characteristics: impairing awareness, motor, focal epilepsy, status epilepticus, self-limited syndrome, psychogenic nonepileptogenic seizures, years between the first and last seizure, years between last seizure and screening, ≥10 lifetime seizures, brain resection for non-seizure indication (e.g., tumor), refractory epilepsy intervention (e.g., resection, neurostimulation), EEG, upper motor neuron exam findings, epileptologist visit, history of febrile seizures, developmental delay, seizure family history.
**3.** ASM characteristics: ASM generation,^25^ coindications (e.g., migraine, neuropathy, tremor), number of current and past ASMs.

Additional patient-reported survey questions assessed attitudes and socioeconomics (Appendix):

1. Personal Impact of Epilepsy Scale^26^: We averaged the 9 seizure questions, for a seizure severity subscale ranging 1 (least bad) to 5 (worst). Anchors referred to the frequency or bothersomeness of seizure effects or aftereffects.
2. ASM burden and appropriateness^27^: We administered the Revised Patient Attitudes Towards Deprescribing scale, averaging the five ASM burden and ASM appropriateness questions on separate subscales, both ranging from 1 (least burdensome; most appropriate) to 5 (most burdensome; least appropriate).
3. Health status: Excellent (1) to poor (5).
4. Current driver’s license.
5. Patient lives alone.
6. How hard is it to pay your bills: Not at all hard (1) to very hard (3).
7. Single-item symptom screeners (1 [never] to 5 [very often]): anxiety, depression, cognitive dysfunction.
8. Pain^28^: None (0) to unbearably severe (10).
9. Maximizer-Minimizer Scale^29^: When ambiguity exists, does the respondent lean towards waiting/seeing (1) versus action (6).
10. General Risk Questionnaire^30^: Not at all (0) to very (10) willing to take risks.

### 2.5. Procedures involving human subjects

The study was approved by all Institutional Review Boards (UM: HUM00209220; SUNY: 2018295; Penn: 858185; JFK: Pro2023-0092; SEIN: 25-113/DB). Each respondent completed informed consent and received $20.

### 2.6. Analysis

We described utility and disutility distributions using descriptive statistics and boxplots. Because utilities (the value of a health state) ranged from 0 to 10 years, disutilities (how much a health problem detracts from the value of a health state) could range from -10 (worst possible detriment, as if going from 10 years in perfect health to immediate death) to +10 (best possible addition, as if saving someone from immediate death and instead living 10 years in perfect health). There were four computed disutilities: 1. ASM disutility (utility of life on an ASM minus utility of life *not* on an ASM) amongst non-seizure states, 2. ASM disutility amongst seizure states, 3. Seizure disutility (utility of life with seizures minus utility of life *without* seizures) amongst non-ASM states, and 4. Seizure disutility amongst ASM states. We reported a cumulative curve showing what percent of responses were above each value.

We then averaged both ASM disutilities together for a single ASM disutility and both seizure disutilities into a single seizure disutility. We plotted these two points on a scatterplot for comparison and calculated Spearman’s correlation coefficient (ρ) with 95% confidence intervals (CI) using 1000 bootstrap resamples.

We then conducted unadjusted and adjusted regressions analyzing the degree to which ASMs and seizures predicted TTO responses. TTO responses were divided by 10 to facilitate logistic regressions with 0-1 bounding,^31^ then transformed back to 0-10 for display. Models included a binomial family and logit link with cluster robust standard errors.

Additional regressions predicted ASM and seizure disutilities. Because disutilities could range from -10 to +10, these analyses were from linear regressions instead of logistic regressions, with residual diagnostics. We interacted ASM and seizure states, in case seizure disutilities depended upon presence of ASMs or vice versa.

Latent Class Analysis (LCA)^32^ sought to identify unobserved classes of individuals using probabilistic, model-based clustering of each respondent’s averaged ASM and seizure disutilities as the two outcomes. We chose the number of latent classes based on the solution with the lowest Bayesian Information Criterion (BIC), to balance model fit with complexity. We reported class probabilities and response means for each class.

As a sensitivity analysis, we conducted Inverse Probability of Selection Weighting (IPSW).^33^ IPSW mitigates selection bias by upweighting respondents who had a lower probability of participating, to simulate a dataset as if all eligible had responded. We fit a logistic regression, including all eligible patients (except SEIN, which could not share EMR data from nonparticipants). The outcome was whether they participated in the survey. Predictors included all EMR variables. We then re-ran the unadjusted main models, weighted by one divided by the predicted probability of participation.

We conducted one set of post-hoc analyses *after* viewing the data. Some respondents provided “positive” ASM disutilities despite the health state assuring against seizures, or “positive” seizure disutilities despite our assumption that seizures would be viewed as negative. During data collection, the live interviewer explained the task and requested clarification when respondents gave inconsistent responses. Still, given persistence of such responses we 1) Stratified datapoints according to whether the patient had an ASM coindication in case this could explain potential ASM benefit independent of seizures, and 2) Repeated main analyses excluding “positive” responses.

For most categorical fields, we included “unsure” clinical fields as “no” instead of listwise deletion in adjusted regressions. We reasoned that it is unclear which approach would be less biased, and “unsure” itself is a substantive response which could be acted upon clinically as if a risk factor is absent. Also, listwise deletion reduces sample size and could impose bias due to missing data mechanisms. Otherwise for continuous clinical (e.g., years of seizures, number of past ASMs) or all survey fields, missing data were handled by listwise deletion.

There was no correction for multiple comparisons, as we focused on effect sizes rather than significance and prioritized only the most potentially clinically important variables, and correction procedures may be overly conservative. Data were analyzed using Stata 17.0 (College Station, TX).

## 3. Results

### 3.1. Population

We screened 2,664 US patients, of whom 930 were eligible and 265 (28%) answered TTO questions (Supplemental Table 1). SEIN’s eligible denominator was unavailable due to data privacy regulations, though their added 71 respondents resulted in a total sample size of 336.

The median patient age was 42 (interquartile range [IQR] 29-61), 183 (54%) were female, 65 (19%) had surrogate respondents, and the median years since most recent epileptic seizure was 3 (IQR 2-7) (Table 1). Comparing participants to nonparticipants, participating patients were statistically significantly less likely to be Black or have a prior ASM discontinuation attempt, and more likely to have motor seizures, a prior brain resection for non-epilepsy indications, and prior discontinuation attempt, but absolute differences were small.

**Table 1:** Population description. Sample sizes are displayed in the Table for continuous variables only if any missing values. ASM = antiseizure medication; szs = seizures.

|  | **Started time tradeoff questions<br>N (%) or Median (interquartile range; N)** |  |  |
| **Variable** | **No<br>(N=670)** | **Yes<br>(N=336)** | **p-value** |
|---|---|---|---|
| Site |  |  | 0.58 |
| Univ Michigan | 362 (54%) | 154 (46%) |  |
| Stichting Epilepsie Instellingen Nederland | 5 (1%) | 71 (21%) |  |
| Univ Pennsylvania | 162 (24%) | 60 (18%) |  |
| John F Kennedy Univ | 69 (10%) | 29 (9%) |  |
| State Univ New York Downstate | 72 (11%) | 22 (7%) |  |
| Respondent |  |  | **<0.001** |
| Patient consented | 10 (1%) | 272 (81%) |  |
| Surrogate consented | 1 (<1%) | 64 (19%) |  |
| No contact | 659 (98%) | 0 (0%) |  |
| Age (current) | 42 (27-62; N=670) | 41 (29-61; N=336) | 0.93 |
| Female | 344 (51%) | 181 (54%) | 0.33 |
| Race |  |  |  |
| White | 445 (66%) | 257 (76%) | 0.11 |
| Black | 159 (24%) | 46 (14%) | **0.03** |
| Asian | 22 (3%) | 10 (3%) | 0.73 |
| Hispanic/Latino |  |  | 0.06 |
| No | 586 (87%) | 306 (91%) |  |
| Yes | 29 (4%) | 16 (5%) |  |
| Unknown | 55 (8%) | 14 (4%) |  |
| Szs impairing awareness |  |  | 0.11 |
| No | 43 (6%) | 44 (13%) |  |
| Yes | 589 (88%) | 267 (79%) |  |
| Unsure | 38 (6%) | 25 (7%) |  |
| Motor szs (myoclon., ton., clon., ton.-clon.) |  |  | **0.01** |
| No | 91 (14%) | 43 (13%) |  |
| Yes | 534 (80%) | 283 (84%) |  |
| Unsure | 45 (7%) | 10 (3%) |  |
| Focal |  |  | 0.18 |
| No | 162 (24%) | 65 (19%) |  |
| Yes | 399 (60%) | 225 (67%) |  |
| Unsure | 109 (16%) | 46 (14%) |  |
| Convulsive status epilepticus |  |  | 0.18 |
| No | 573 (86%) | 299 (89%) |  |
| Yes | 77 (11%) | 36 (11%) |  |
| Unsure | 20 (3%) | 1 (<1%) |  |
| Self-limited epilepsy syndrome |  |  | 0.08 |
| No | 638 (95%) | 322 (96%) |  |
| Yes | 23 (3%) | 14 (4%) |  |
| Unsure | 9 (1%) | 0 (0%) |  |
| Psychogenic nonepileptic szs |  |  | 0.78 |
| No | 612 (91%) | 307 (91%) |  |
| Yes | 21 (3%) | 13 (4%) |  |
| Unsure | 37 (6%) | 16 (5%) |  |
| Age at first epileptic sz | 18 (9-36; N=632) | 19 (11-36; N=335) | 0.26 |
| Years first to most recent epileptic sz | 9.0 (2.9-20.0; N=631) | 9.7 (2.6-22.0; N=335) | 0.13 |
| Years since most recent epileptic sz | 4.0 (2.0-7.7; N=670) | 3.3 (2.0-7.1; N=336) | 0.32 |
| ≥10 lifetime epileptic szs |  |  | 0.05 |
| No | 252 (38%) | 104 (31%) |  |
| Yes | 275 (41%) | 179 (53%) |  |
| Unsure | 143 (21%) | 53 (16%) |  |
| Invasive treatments |  |  |  |
| Brain resection not specifically for epilepsy | 53 (8%) | 36 (11%) | **0.01** |
| Refractory epilepsy – any intervention | 30 (4%) | 24 (7%) | 0.23 |
| Refractory epilepsy – resection | 13 (2%) | 17 (5%) | 0.06 |
| Family history of epilepsy |  |  | 0.15 |
| No | 350 (52%) | 179 (53%) |  |
| Yes | 137 (20%) | 84 (25%) |  |
| Not mentioned | 183 (27%) | 73 (22%) |  |
| Childhood febrile szs |  |  | **0.01** |
| No | 387 (58%) | 213 (63%) |  |
| Yes | 31 (5%) | 30 (9%) |  |
| Not mentioned | 252 (38%) | 93 (28%) |  |
| Developmental delay | 151 (23%) | 65 (19%) | 0.83 |
| Epileptiform finding ever on EEG |  |  | 0.29 |
| Not epileptiform | 262 (39%) | 118 (35%) |  |
| Epileptiform | 344 (51%) | 195 (58%) |  |
| Not performed | 47 (7%) | 12 (4%) |  |
| Had an EEG but unsure of result | 17 (3%) | 11 (3%) |  |
| Etiology |  |  |  |
| Unknown | 414 (62%) | 203 (60%) | 0.29 |
| Structural | 223 (33%) | 109 (32%) | 0.65 |
| Infectious | 53 (8%) | 22 (7%) | 0.98 |
| Genetic | 9 (1%) | 4 (1%) | 0.79 |
| Immune | 5 (1%) | 2 (1%) | 1.00 |
| Motor abnormalities on exam | 67 (10%) | 32 (10%) | 0.37 |
| Prev. unsuccess. attempt at ASM discont. |  |  | **0.04** |
| No | 476 (71%) | 251 (75%) |  |
| Yes | 108 (16%) | 63 (19%) |  |
| Unsure | 86 (13%) | 22 (7%) |  |
| Predicted 2-year post-withdrawal sz risk | 62% (44%-78%; N=627) | 64% (47%-80%; N=335) | 0.60 |
| # current ASMs, median (IQR) | 1 (1-2; N=670) | 1 (1-2; N=336) | 0.44 |
| ASM generation |  |  |  |
| First | 172 (26%) | 88 (26%) | 0.57 |
| Second | 544 (81%) | 266 (79%) | 0.46 |
| Third | 182 (27%) | 115 (34%) | 0.41 |
| # prior ASMs | 1 (0-2; N=651) | 1 (0-3; N=334) | 0.86 |
| ASM coindication (from chart only) |  |  |  |
| Any | 42 (6%) | 20 (6%) | 0.50 |
| Migraine | 23 (3%) | 16 (5%) | 0.08 |
| Mood | 11 (2%) | 0 (0%) | **0.04** |
| Neuropathy | 10 (1%) | 3 (1%) | 0.66 |
| Tremor | 3 (<1%) | 3 (1%) | 0.24 |
| Any ASM coindication (chart plus survey) | ** | 103 (31%) | N/A |
| Charlson comorbidity index | 0 (0-2; N=670) | 0 (0-2; N=336) | 0.64 |
| Ever seen an epileptologist |  |  | 0.52 |
| No | 72 (11%) | 33 (10%) |  |
| Yes | 566 (84%) | 294 (88%) |  |
| Unsure | 32 (5%) | 9 (3%) |  |
| Education | ** |  |  |
| Less than high school | ** | 28 (8%) |  |
| High school | ** | 140 (42%) |  |
| More than high school | ** | 167 (50%) |  |
| Not reported | ** | 1 (<1%) |  |
| Current health status | ** |  |  |
| Excellent | ** | 29 (9%) |  |
| Very good | ** | 106 (32%) |  |
| Good | ** | 128 (38%) |  |
| Fair | ** | 64 (19%) |  |
| Poor | ** | 9 (3%) |  |
| Not reported | ** | 0 (0%) |  |
| Driver's license | ** |  |  |
| No | ** | 99 (29%) |  |
| Yes | ** | 237 (71%) |  |
| Not reported | ** | 0 (0%) |  |
| Lives alone | ** |  |  |
| No | ** | 233 (69%) |  |
| Yes | ** | 102 (30%) |  |
| Not reported | ** | 1 (<1%) |  |
| How hard is it to pay your bills | ** |  |  |
| Not at all hard | ** | 238 (71%) |  |
| Somewhat hard | ** | 69 (21%) |  |
| Very hard | ** | 28 (8%) |  |
| Not reported | ** | 1 (<1%) |  |
| Risk-taking tendency, 0 (least) – 10 (most) | ** | 5 (4-7; N=302/305)* |  |
| Leans towards/against action, 1 (strongly wait/see) – 6 (strongly action) | ** | 5 (3-6; N=303/305)* |  |

\*These questions were added after the main survey began, based upon subsequent investigator discussion regarding their theoretical importance. Thus, they were added after 31 participants had already completed the survey and were asked of the following 305 participants.

### 3.2. Utility and disutility distributions

Mean (median) utilities from best to worst were mean 8.9 (10.0) for the state with no seizures and no ASM, mean 8.8 (10.0) for no seizures with ASMs, mean 6.3 (7.0) for seizures without ASMs, and mean 5.6 (5.0) for seizures despite ASMs (Supplemental Table 2, Figure 1). Responses to all states ranged from 0 to 10.

**Figure 1:**
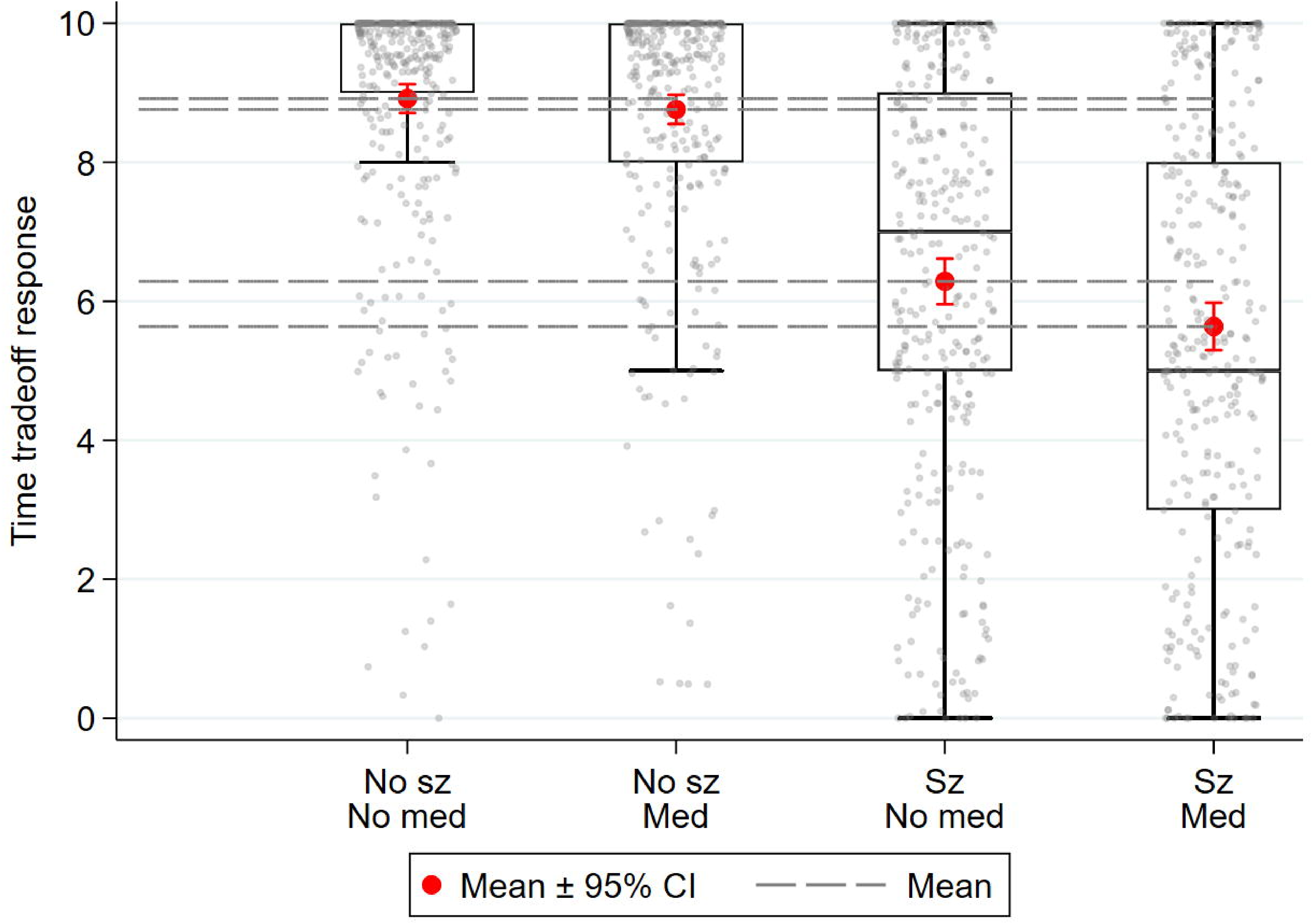
Distributions of utilities for the four states. Plots summarize the four health states rated by each participant: with versus without seizures (“sz”) and without versus without antiseizure medication (“med”). Each datapoint represents the answer to the following question: “How many years living in perfect health would seem about equal to 10 years living in each scenario?” A response close to 10 would indicate that the participant thought a health state was almost as good as perfect health, whereas a response close to 0 would indicate that the participant thought a health state was almost as bad as being dead. Boxplots represent the interquartile range (box), and the min/max datapoint above/below each quartile within 1.5 * (the interquartile range) (whiskers).

Mean (median) disutilities from best to worst were mean -0.2 (0.0) for ASMs in non-seizure states, mean -0.6 (0.0) for ASMs in seizure states, mean -2.6 (-2.0) for seizures in non-ASM states, and mean -3.1 (-3.0) for seizures in ASM states (Supplemental Table 3, Figure 2).

**Figure 2:**
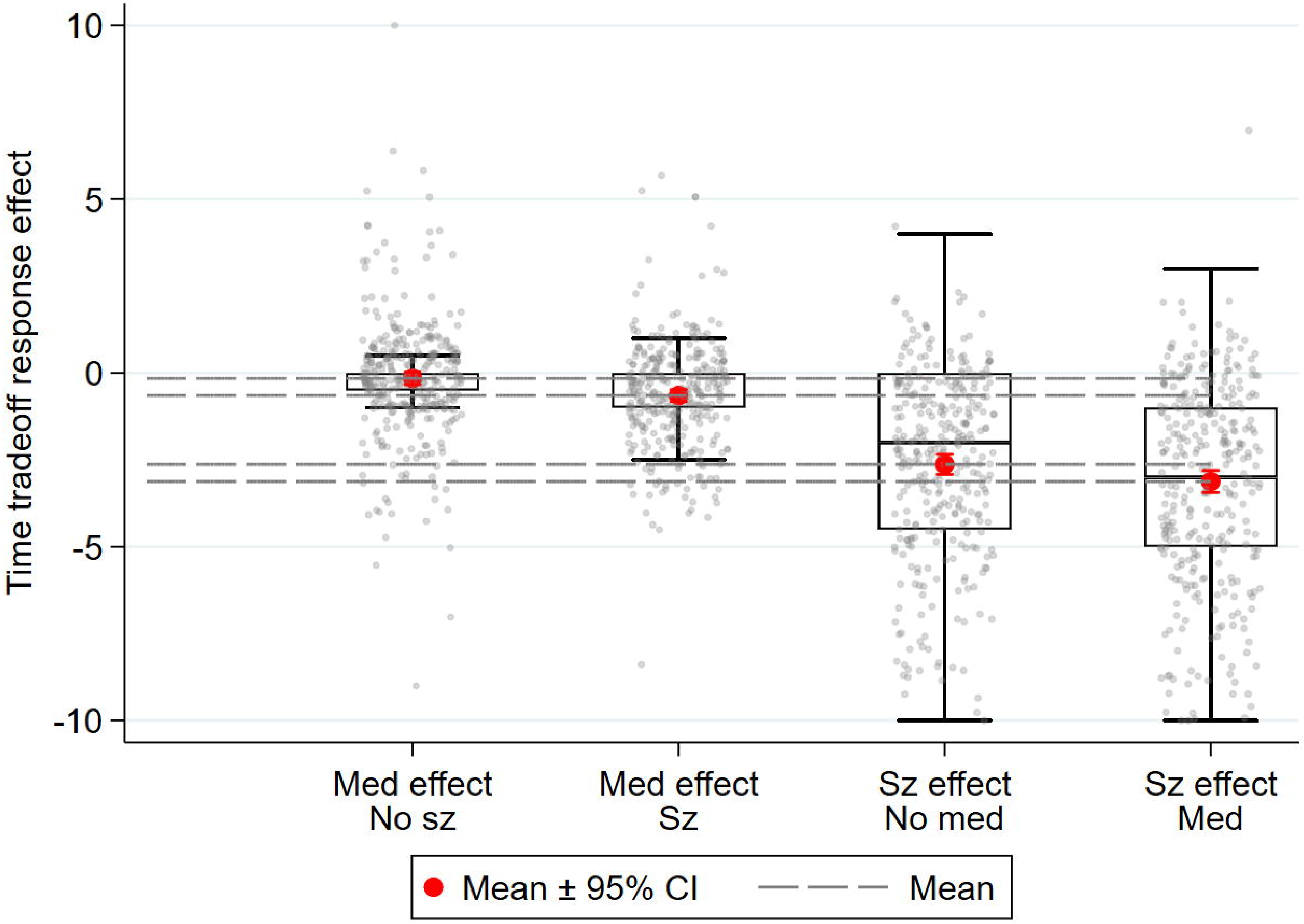
Distributions of disutilities for seizures (sz) and antiseizure medication (med). Each of these four plots represents a difference between two states, with possible responses ranging from -10 to +10. For example, the “Med effect, No sz” plot displays for each patient the difference between the “yes med, no sz” rating minus the “no med, no sz” rating. Thus, negative is a detriment, whereas positive is a gain in quality of life.

The interaction between seizures and ASM disutilities was not significant (p=0.20). Still, based on nonoverlapping confidence intervals, the mean ASM disutility was worse for seizure states (-0.6 years; 95% CI -0.8 to -0.4) than non-seizure states (-0.2 years; 95% CI -0.3 to 0.0). Similarly, the mean seizure disutility was worse for ASM states (-3.1 years; 95% CI -3.4 to -2.8) than non-seizure states (-2.6 years; 95% CI -2.9 to -2.3). The unadjusted averaged disutility was -2.9 years (95% CI -3.2 to -2.6) for seizure states and -0.4 (95% CI -0.5 to -0.3) for ASMs.

Considerable heterogeneity existed in both ASM and seizure disutilities (Supplemental Tables 2-3, Figures 1-3, Supplemental Figure 2). For example, 46% endorsed any disutility (worse than 0) from ASMs amongst seizure states, while 25%, 10%, and 2% endorsed disutilities worse than -1, -2, or -3 years, respectively. These numbers for seizure disutility among ASM states were: 77%, 66%, 52%, and 43%, respectively. Responses did not clearly differ by ASM coindications (Supplemental Figure 3).

**Figure 3:**
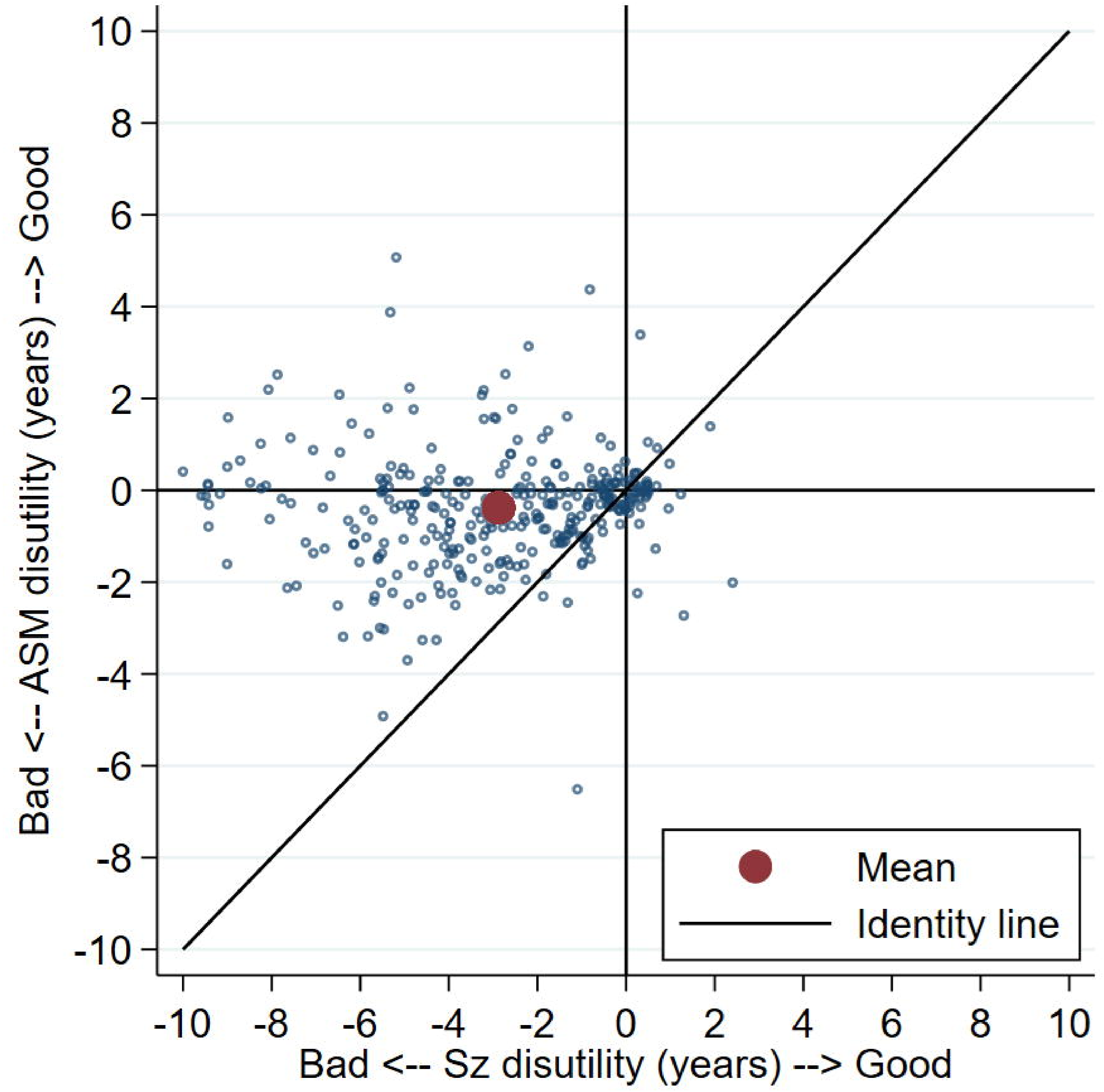
ASM versus seizure disutilities. The ASM disutility (Y-axis) for each participant represents the average ASM disutility for seizure and non-seizure states. The seizure disutility (X-axis) for each participant represents the average seizure disutility for ASM and non-ASM states.

Correlation was weak between ASM versus seizure averaged disutilities (ρ=0.19; 95% CI 0.08-0.30; Figure 3). Visually, the main element of clustering included 17% with both ASM and seizure disutilities of 0. Latent Class Analysis yielded the lowest BIC for a 3-group solution (Supplemental Table 4). Supplemental Figure 4 displays class probabilities and means within each class, separating classing largely according to seizure disutility rather than ASM disutility.

Weighted unadjusted results according to the probability of participation had only trivial effects on disutility estimates (Supplemental Table 5). Thirteen respondents (4% of 336) indicated a positive seizure disutility and 53 (16%) indicated a positive ASM disutility. Amongst patients without an ASM coindication, 36 (15% of 233) indicated a positive ASM disutility (Supplemental Table 6). Excluding positive responses disutilities shifted more negative slightly (Supplemental Table 7). For example, the mean ASM disutility was -0.6 for non-seizure states and -0.9 for seizure states, instead of -0.2 and -0.6, respectively, in the main analysis.

### 3.3. Utility and disutility predictors

By far, seizure states had the largest effect on utilities (Table 2). Other less potent but significant predictors (p<0.05) included ASM versus non-ASM states and sites.

**Table 2:** Multivariable regression predicting utilities. Unadjusted 1319 responses were from 336 responders. The unadjusted disutility and 95% confidence interval (CI) was -2.9 (-3.2—2.6) for seizure states and -0.4 (-0.5—0.3) for antiseizure medication (ASM). In the regression responses were analyzed on a scale from 0 to 1. But for this Table, all regression output was multiplied by 10 for a displayed scale between 0 to 10 to be consistent with the rest of data presentation. So, a response like “-2.9” refers to a 2.9-year disutility comparing states rated from 0 to 10.

|  | **Adjusted 1** |  | **Adjusted 2** |  |
|  | **+ EMR data** |  | **+ survey data** |  |
| **N responses** | 1307 |  | 1099 |  |
| **N responders** | 332/336* (99%) |  | 285/330** (86%) |  |
| **Variable** | **Disutility** | **CI** | **Disutility** | **CI** |
|---|---|---|---|---|
| TTO state |  |  |  |  |
| Seizure | **-2.9** | **-3.1--2.6** | **-2.9** | **-3. 2--2.6** |
| ASM | **-0.4** | **-0.5--0.3** | **-0.4** | **-0.5--0.2** |
| Site |  |  |  |  |
| JFK | **-1. 3** | **-2.1--0.5** | **-1.4** | **-2.3--0.5** |
| Penn | **-0.8** | **-1.4--0.1** | **-0.8** | **-1.5--0.1** |
| SEIN | 0.5 | -0.2-1.2 | 0.5 | -0.5-1.4 |
| SUNY | -1.1 | -2.3-0.1 | **-1. 4** | **-2.5--0.2** |
| UM | Ref | Ref | Ref | Ref |
| Surrogate | 0.5 | -0.3-1.3 | 0.8 | -0.1-1.6 |
| Age per decade | -0.0 | -0.2-0.2 | -0.0 | -0.2-0.2 |
| Female sex | 0.1 | -0.4-0.5 | 0.2 | -0.3-0.7 |
| White | 0.1 | -0.5-0.6 | 0.2 | -0.4-0.7 |
| Hispanic/Latino | 0.7 | -0.2-1.6 | 0.8 | -0.1-1.8 |
| Charlson | -0.0 | -0.2-0.1 | -0.0 | -0.2-0.1 |
| Impairing awareness | 0.1 | -0.6-0.7 | 0.0 | -0.7-0.7 |
| Motor seizures | 0.1 | -0.5-0.6 | 0.1 | -0.6-0.7 |
| Focal | 0.0 | -0.5-0.6 | -0.1 | -0.7-0.5 |
| Status epilepticus | 0.2 | -0.6-1.0 | 0.4 | -0.5-1.2 |
| Self-limited syndrome | 0.2 | -1.1-1.5 | 0.2 | -1.1-1.5 |
| PNES | -1. 3 | -2. 6-0.1 | -1. 3 | -2.6-0.1 |
| Years seizures | 0.0 | -0.0-0.0 | 0.0 | -0.0-0.0 |
| Years seizure-free | 0.0 | -0.0-0.1 | 0.0 | -0.0-0.0 |
| At least 10 seizures | -0.0 | -0.5-0.5 | -0.1 | -0.6-0.4 |
| Brain resection- other | 0.1 | -0.7-0.9 | 0.2 | -0.6-1.1 |
| Refr. epi intervention | 0.1 | -1. 0-1.1 | 0.3 | -0.9-1.5 |
| Family history | -0.3 | -0.8-0.3 | -0.1 | -0.7-0.6 |
| Febrile seizures | -0.0 | -0.8-0.7 | -0.2 | -1.0-0.6 |
| Developmental delay | -0.2 | -1.1-0.7 | -0.3 | -1.3-0.7 |
| Epileptiform EEG |  |  |  |  |
| Yes | 0.1 | -0.4-0.6 | 0.0 | -0.4-0.5 |
| Not performed | -0.5 | -1. 9-1.0 | 0.3 | -1.1-1.6 |
| Unknown etiology | 0.3 | -0.2-0.8 | 0.3 | -0.2-0.8 |
| Motor exam abnormal | -0.3 | -1. 3-0.6 | -0.4 | -1.4-0.5 |
| Prior discont. attempt | 0.1 | -0.5-0.7 | 0.1 | -0.5-0.7 |
| First-gen ASM | -0.0 | -0.7-0.6 | 0.1 | -0.7-0.8 |
| # current ASMs | -0.0 | -0.4-0.3 | -0.0 | -0.4-0.4 |
| # past ASMs | -0.1 | -0.2-0.1 | -0.1 | -0.2-0.1 |
| ASM coindication | 0.1 | -0.4-0.6 | 0.3 | -0.3-0.8 |
| Epileptologist | 0.6 | -0.2-1.4 | 0.4 | -0.4-1.2 |
| Education | - | - |  |  |
| HS | - | - | -0.5 | -1.5-0.4 |
| > HS | - | - | -0.2 | -1.1-0.8 |
| Health status | - | - |  |  |
| Good | - | - | -0.4 | -1.0-0.1 |
| VG/Exc. | - | - | -0.6 | -1.4-0.1 |
| Driver’s license | - | - | -0.1 | -0.8-0.6 |
| Lives alone | - | - | -0.1 | -0.8-0.6 |
| How hard to pay bills | - | - |  |  |
| Somewhat | - | - | -0.2 | -0.8-0.4 |
| Very | - | - | 0.3 | -0.6-1.3 |
| Anxiety | - | - | -0.0 | -0.3-0.2 |
| Depression | - | - | 0.1 | -0.2-0.3 |
| Cog. dysfunction | - | - | -0.1 | -0.3-0.2 |
| Pain | - | - | -0.0 | -0.1-0.1 |

\*Missing 4 respondents because 2 lacked number of past ASMs, 1 lacked years of seizures, and 1 lacked outcome responses.
\*\*The final questions (anxiety, depression, cognitive dysfunction, pain) were added soon after the main survey started due to their theoretical importance, thus these questions were asked of 330, not 336, participants. Additional patients were omitted by listwise deletion largely due to nonresponse to the final symptom survey question (cognitive dysfunction N=23; anxiety N=20; pain N=8; depression N=7).

Linear regressions of disutilities (ranging -10 to +10) demonstrated approximately normally distributed residuals without a clear trend across most fitted y-values (Supplemental Figure 5), supporting modeling choices. There were no unadjusted predictors of ASM disutility (Table 3). Limited weak but significant adjusted predictors of worse (more negative) ASM disutility included younger age and leaning away from action on the Maximizer-Minimizer scale. Seizure disutility had several significant unadjusted predictors of more negative responses such as site, patients not on a first-generation ASM, and higher education. Adjusted predictors of worse seizure disutility included site, male sex, (unexpectedly) absence of status epilepticus, shorter years seizure-free, and greater belief in ASM appropriateness. Absolute effects of all variables were similar when excluding “positive” disutilities (Supplemental Table 8).

**Table 3:** Multivariable regression predicting disutilities (Dis.) of antiseizure medications and seizures. Disutilities are scaled to range maximally from -10 to +10 years. CI = 95% confidence interval.

|  | **Antiseizure medication (ASM)** |  |  |  | **Seizure** |  |  |  |
|  | **Unadjusted** |  | **Adjusted** |  | **Unadjusted** |  | **Adjusted** |  |
| **N responders** |  |  | 264/305* (87%) |  |  |  | 262/305* (86%) |  |
| **Variable** | **Dis.** | **CI** | **Dis.** | **CI** | **Dis.** | **CI** | **Dis.** | **CI** |
|---|---|---|---|---|---|---|---|---|
| Site (Ref=UM) |  |  |  |  |  |  |  |  |
| JFK | -0.4 | -0.9-0.1 | -0.4 | -1.1-0.2 | **-1.6** | **-2.6—0.6** | **-1.3** | **-2.5--0.1** |
| Penn | 0.1 | -0.2-0.5 | 0.1 | -0.3-0.6 | **-1.4** | **-2.1—0.6** | **-1.5** | **-2.4--0.6** |
| SEIN | -0.1 | -0.4-0.3 | -0.3 | -1.1-0.4 | 0.1 | -0.6-0.8 | -0.0 | -1.5-1.4 |
| SUNY | -0.4 | -0.9-0.2 | -0.7 | -1.4-0.1 | **-1.4** | **-2.6—0.3** | **-2.3** | **-3.7--0.8** |
| Surrogate | -0.1 | -0.5-0.2 | -0.5 | -1.2-0.1 | 0.3 | -0.4-1.0 | 0.7 | -0.6-1.9 |
| Age (per decade) | 0.1 | 0.0-0.2 | **0.2** | **0.1-0.3** | 0.1 | -0.1-0.2 | 0.1 | -0.1-0.4 |
| Female sex | -0.1 | -0.4-0.2 | -0.1 | -0.5-0.2 | 0.3 | -0.3-0.8 | **0.7** | **0.0-1.4** |
| White | -0.2 | -0.5-0.1 | -0.3 | -0.7-0.1 | 0.6 | 0.0-1.3 | 0.1 | -0.7-1.0 |
| Hispanic/Latino | 0.0 | -0.6-0.6 | 0.0 | -0.7-0.8 | 0.6 | -0.7-1.9 | 0.5 | -1.0-2.0 |
| Charlson | 0.0 | 0.0-0.1 | 0.0 | -0.1-0.1 | -0.1 | -0.2-0.1 | -0.2 | -0.4-0.1 |
| Impair. aware. | 0.0 | -0.3-0.3 | -0.2 | -0.7-0.3 | -0.3 | -1.0-0.4 | -0.5 | -1.4-0.4 |
| Motor seizures | 0.1 | -0.3-0.5 | 0.5 | -0.0-1.0 | -0.1 | -0.9-0.7 | 0.3 | -0.7-1.3 |
| Focal | 0.1 | -0.1-0.4 | 0.1 | -0.3-0.5 | -0.1 | -0.7-0.5 | -0.3 | -1.1-0.5 |
| Status epilepticus | 0.0 | -0.4-0.4 | -0.1 | -0.7-0.4 | 0.9 | 0.0-1.8 | **1.4** | **0.3-2.4** |
| Self-lim. syndrome | 0.0 | -0.7-0.7 | 0.1 | -0.7-0.9 | 0.8 | -0.6-2.2 | 0.3 | -1.3-1.9 |
| PNES | 0.0 | -0.6-0.7 | 0.2 | -0.7-1.1 | -1.0 | -2.4-0.5 | -0.8 | -2.5-0.9 |
| Years seizures | 0.0 | 0.0-0.0 | -0.0 | -0.0-0.0 | 0.0 | 0.0-0.0 | 0.0 | -0.0-0.0 |
| Years seizure-free | 0.0 | 0.0-0.0 | -0.0 | -0.0-0.0 | 0.0 | 0.0-0.1 | **0.1** | **0.0-0.1** |
| At least 10 seizures | 0.0 | -0.2-0.3 | 0.1 | -0.3-0.5 | 0.4 | -0.1-1.0 | 0.1 | -0.7-0.9 |
| PIES seizure | -0.2 | -0.4-0.1 | 0.0 | -0.3-0.4 | -0.2 | -0.7-0.3 | 0.0 | -0.6-0.7 |
| ASM burden | -0.2 | -0.4-0.0 | -0.1 | -0.3-0.2 | 0.0 | -0.4-0.3 | -0.4 | -0.9-0.2 |
| ASM approp. | -0.1 | -0.2-0.1 | -0.0 | -0.2-0.2 | 0.3 | 0.0-0.6 | **0.5** | **0.1-1.0** |
| Brain resect., other | -0.2 | -0.7-0.2 | -0.4 | -1.0-0.2 | -0.9 | -1.8-0.0 | -0.1 | -1.3-1.1 |
| Refr. epi intervent. | -0.1 | -0.6-0.4 | -0.4 | -1.2-0.3 | 0.0 | -1.0-1.1 | 0.6 | -0.8-2.0 |
| Family history | -0.2 | -0.5-0.1 | -0.1 | -0.5-0.3 | -0.2 | -0.9-0.4 | 0.2 | -0.6-1.0 |
| Febrile seizures | 0.2 | -0.3-0.7 | 0.5 | -0.1-1.1 | 0.6 | -0.4-1.6 | 0.2 | -1.0-1.4 |
| Develop. delay | 0.1 | -0.3-0.4 | 0.1 | -0.5-0.7 | 0.6 | -0.1-1.3 | 0.4 | -0.8-1.6 |
| Epileptiform EEG |  |  |  |  |  |  |  |  |
| Yes | 0.0 | -0.3-0.3 | 0.2 | -0.2-0.6 | 0.5 | -0.1-1.1 | 0.7 | -0.0-1.4 |
| Not performed | 0.2 | -0.5-0.9 | 0.6 | -0.4-1.6 | 0.3 | -1.2-1.8 | -0.0 | -1.9-1.9 |
| Unknown etiology | -0.1 | -0.4-0.2 | -0.2 | -0.6-0.1 | 0.3 | -0.2-0.9 | 0.4 | -0.4-1.1 |
| Motor exam abn. | 0.0 | -0.5-0.4 | 0.1 | -0.7-0.8 | -0.1 | -1.0-0.9 | -0.6 | -2.2-0.9 |
| Prior disc. attempt | 0.0 | -0.3-0.4 | 0.0 | -0.4-0.5 | 0.1 | -0.7-0.8 | -0.0 | -0.9-0.8 |
| First-gen ASM | 0.0 | -0.3-0.3 | 0.2 | -0.3-0.6 | **0.8** | **0.2-1.5** | 0.8 | -0.1-1.7 |
| # current ASMs | 0.0 | -0.2-0.2 | -0.1 | -0.4-0.2 | 0.2 | -0.2-0.5 | -0.3 | -0.8-0.3 |
| # past ASMs | 0.0 | 0.0-0.1 | 0.0 | -0.1-0.1 | 0.0 | -0.1-0.2 | -0.2 | -0.4-0.1 |
| ASM coindication | 0.0 | -0.2-0.3 | 0.2 | -0.2-0.6 | 0.5 | -0.1-1.1 | 0.6 | -0.1-1.3 |
| Epileptologist | -0.1 | -0.5-0.3 | -0.3 | -0.8-0.3 | -0.3 | -1.1-0.6 | -0.0 | -1.1-1.1 |
| Education |  |  |  |  |  |  |  |  |
| HS | 0.1 | -0.4-0.6 | 0.5 | -0.2-1.2 | **-1.3** | **-2.4—0.2** | -0.2 | -1.6-1.2 |
| > HS | 0.1 | -0.4-0.6 | 0.2 | -0.5-0.9 | -1.0 | -2.1-0.1 | -0.3 | -1.7-1.1 |
| Health status |  |  |  |  |  |  |  |  |
| Good | -0.1 | -0.4-0.2 | -0.1 | -0.5-0.3 | -0.1 | -0.8-0.5 | -0.3 | -1.1-0.5 |
| VG/Exc. | -0.2 | -0.6-0.1 | -0.5 | -1.0-0.1 | -0.1 | -0.9-0.6 | -0.6 | -1.7-0.4 |
| Driver’s license | 0.0 | -0.3-0.3 | -0.4 | -0.9-0.1 | -0.5 | -1.2-0.1 | -0.5 | -1.4-0.5 |
| Lives alone | 0.1 | -0.2-0.4 | 0.1 | -0.4-0.7 | 0.4 | -0.2-1.0 | -0.0 | -1.0-1.0 |
| Hard to pay bills |  |  |  |  |  |  |  |  |
| Somewhat | -0.3 | -0.6-0.0 | 0.0 | -0.5-0.5 | -0.2 | -0.9-0.5 | 0.2 | -0.7-1.1 |
| Very | -0.1 | -0.5-0.4 | 0.1 | -0.5-0.8 | -0.4 | -1.4-0.6 | -0.1 | -1.4-1.2 |
| Anxiety | 0.0 | -0.1-0.1 | 0.1 | -0.0-0.3 | 0 | -0.2-0.2 | 0.1 | -0.3-0.4 |
| Depression | -0.1 | -0.2-0.0 | -0.1 | -0.3-0.1 | -0.1 | -0.3-0.2 | -0.2 | -0.5-0.2 |
| Cog. dysfunction | 0.0 | -0.1-0.1 | -0.0 | -0.2-0.1 | 0.1 | -0.1-0.3 | 0.3 | -0.0-0.6 |
| Med maximizer | 0.1 | 0.0-0.2 | **0.1** | **0.0-0.2** | 0.2 | 0.0-0.4 | 0.2 | -0.1-0.4 |
| Risk taking | 0.0 | -0.1-0.1 | -0.0 | -0.1-0.1 | 0.1 | 0.0-0.2 | 0.1 | -0.0-0.2 |

\*The denominator was 305 because the med maximizer and risk-taking questions were added to the survey later due to their theoretical importance. These variables were not included in Table 2 because they were less theorized to affect health state utilities. However, they appear in Table 3 because they could affect a person’s perception of the disutility from ASMs or seizures. Slightly different numerators are explained by not all respondents choosing to rate all four time tradeoff states.

## 4. Discussion

We measured disutilities from being on ASMs and/or having seizures, in a population of adults with epilepsy who have been seizure-free at least one year. Seizures were viewed on average as almost an order of magnitude worse than having to take ASMs (disutilities: seizure -2.9 versus ASM -0.4). Although somewhat at odds with broader literature documenting frequent ASM side effects,^2^ it could reflect studying seizure-free patients who have likely found a stable regimen. Continued drug development also offers an ever-expanding array of alternatives in case one ASM is poorly tolerated.^34^ It is also a testament to the severe biopsychosocial consequences experienced by patients from seizures.^4,35^ However, considerable variation existed. Responses to all health states spanned the entire 0 to 10. Forty-six percent endorsed any disutility from ASMs amongst seizure states, and approximately 10%-20% of respondents endorsed a sizeable detriment from continued ASM treatment. The seizure disutility was also far greater than all other constructs that we measured, such as pain, living alone, anxiety, cognitive dysfunction, depression, general medical comorbidities, overall health status, and financial strain.

Variability was mostly difficult to predict. No specific latent classes were identified, and we hypothesize that the largest cluster with all disutilities being 0 perhaps were more reluctant to engage in the question rather than providing truly 0 disutilities. However, some predictors emerged. Respondents generally wishing to maximize their medical care indicated favorable ASM attitudes. This was consistent with prior work indicating given individuals more medication-receptive to action may be more willing to take medication across conditions. Older age also predicted more favorable ASM attitudes. One might have expected older age would predict more negative ASM attitudes. ASMs have special implications for aging-related comorbidities such as falls,^36^ osteoporosis,^37^ lipids,^38^ and cognition.^2^ Pharmacokinetic/dynamic changes with age increase susceptibility to adverse effects;^39^ and older adults with chronic conditions experience high polypharmacy,^40^ underscoring generally high desire to deprescribing nonessential medications.^41^ However, greater life experience and a longer history of living with epilepsy and its treatments may have led to different or adapted attitudes towards ASMs.

Seizures could have stronger influences in younger people who are becoming independent or beginning their working or family lives, and higher degrees of polypharmacy could decrease the burden of any individual medication. Many factors were *not* correlated with ASM disutilities, such as older-generation ASM, overall comorbidity index, or even the overall ASM burden subscale.

Seizure disutilities had more prominent differences across sites and sexes than ASM utilities, suggesting that whereas biological effects of ASMs may be more uniform across populations, whereas sociocultural contexts and belief structures may vary more regarding the perceived impact of seizures. Finding that status epilepticus predicted more positive seizure disutility was unexpected. Type I errors from multiple comparisons are possible; we also acknowledge that TTO is a complex task potentially with noise, and multivariable adjustment introduces complex variable relationships.

One interesting incidental finding was possible interaction between ASM and seizure states; while the p<0.05, the confidence intervals were not overlapping. Seizures magnified the disutility of ASMs, and vice versa. Perhaps patients who has seizures despite ASMs feels their ASMs as worse than the patient who is seizure-free on ASMs due to the psychological knowledge of taking an ineffective intervention. And yet, it is commonplace for patients with drug-refractory epilepsy to persist on multi-polypharmacy due to the desire for treatment despite uncertainty surrounding the benefit of any given medication. This could encourage clinicians to be more judicious about paring away potentially ineffective ASMs. Or the patient who has seizures despite ASMs is more disappointed than the one who has seizures off ASMs.

Seizure and ASM disutilities were only very weakly correlated with each other. ASM discontinuation is almost certainly a preference-sensitive decision, meaning the “right” answer will likely vary across patients. These results underscore the need to consider *both* seizure and ASM impacts as distinct constructs and then balanced during clinical care.

Other studies have measured health state utilities relevant to seizures.^11^ However, one key limitation of past studies is that patients generally rate only their current health state, so any comparison between health states is indirect between patients and confounded.^20,42–44^ In contrast, our respondents each rated four likely familiar health states. This allowed for the analysis of within-person fixed effects for ASMs and seizures controlling for unmeasured factors. Many other studies have evaluated health-related quality of life instruments (e.g., Quality of Life in Epilepsy^45^). But such scales cannot be properly translated into utilities for decision analyses, and scales like the EQ-5D also have been used but require translation into another metric like TTO.^46^ We are aware of at least one other TTO study^20^ of 57 adults with mostly well-controlled epilepsy in the 1980’s-1990’s at a single hospital, which found a mean TTO result of 0.92 out of 1, 70% of whom were seizure-free in the last year. However, our study provides richer detail about correlations with patient characteristics and within-person effects.

### 4.1. Limitations

1. While these results suggest that seizures are viewed as more severe than ASM consequences on average, they cannot yet determine who should consider deprescribing or when. Our questions focused specifically on how patients rate health states rather than attitudes towards discontinuing ASMs. Rather, these results represent a key step towards future simulation-based Markov decision analytic modeling, which will weigh the certainty of daily ASM effects versus the probability of seizures and mortality.
2. Measuring “true” estimate of health state utilities is challenging, as measurement error is inherent to all available approaches. All estimates are the patient’s perceptions in response to hypothetical states (even if they have experienced each state before) and responses represent a combination of the patient’s true attitude plus interaction with the prompt. For example, 4% provided positive seizure disutilities despite seizure expected to be a negative experience and administration with real-time study investigator support during surveys to clarify instructions. TTO also speaks in terms of certainty (will or will not have seizures) and thus does not incorporate psychological aspects related to uncertainty, biases are possible regarding loss aversion and nonlinear decision weights,^47^ and direct tradeoff tasks like TTO may attenuate results compared to indirect measures (e.g., typical QOL scales) or direct tasks that that do not involve hypothetically giving up life (e.g., visual analogue scales).^11,20^ Still, we see TTO as the optimal approach here. For example, standard gamble is an alternative method for measuring utilities that deals with probabilities and may map better onto expected utility theory.^15^ However, standard gamble poses key drawbacks regarding numeracy-related challenges manipulating probabilities, and TTO may have higher test-retest reliability.^48^ TTO thus represents an accepted, well-established preference elicitation technique with lower cognitive burden.^15^
3. Only so many health states are possible to evaluate within a single survey, each of which must balance specificity versus generalizability. For example, some studies have found large differences between seizure versus seizure-free states,^49^ while others suggest that utilities worsen gradually with increasing seizure burden.^44,50^ Our approach rating 4 health states sought to balance granularity regarding key states of interest, without creating excessive survey burden by asking too many states, and also by including seizure types in our analyses so we could distinguish effects of such factors on seizure state utilities.
4. No survey can generalize to all patients. However, we included diverse respondents across five sites, including some international representation. Future work could apply these same methods to other populations or clinical contexts in epilepsy care.
5. Nonresponse bias is possible. Though we specifically measured EMR data to compare respondents versus nonrespondents, conclusions were unchanged when reweighting by the inverse probability of response.
6. It is not possible to measure all variables that distinguish patients. However, we measured and adjusted for the independent effect of a wide range of biopsychosocial covariates, including surrogate responder status, both seizure characteristics, and broader medical attitudes.

## 5. Conclusion

Seizures were generally rated worse than ASMs, though considerable variation existed. Disutilities were mostly difficult to predict, though some features such as geography, age, and medical maximizing attitudes had some predictive value. Interestingly, ASM disutilities were possibly magnified by seizures, which could encourage clinicians to be more aggressive about paring away ineffective treatments in drug-refractory patients. Also, seizure and ASM attitudes were only weakly correlated, suggesting that clinicians should explore both separately. Using these results, our planned future decision analysis will weigh the less severe but constant disutility of ASMs compared to the more severe but probabilistic disutility of seizures.

### Test yourself

1. What does a disutility measure?

a. How much a health state is worth compared with perfect health
b. How much a health problem detracts from quality of life
c. Number of years living with epilepsy
d. How often a patient experiences side effects
e. Treatment cost

### Answer: b. How much a health problem detracts from quality of life

2. What factor was associated with less ASM-related detriment to quality of life?

a. Prior ASM discontinuation attempt
b. Older age
c. Seizures
d. Number of ASMs
e. Depression Answer: b. Older age
3. What is the main advantage of participants rating all four time trade-off questions?

a. It measures how likely seizures are to occur after ASM discontinuation
b. It lets patients decide whether to stay on ASMs
c. It corrects for differences between different study sites
d. It makes the survey shorter for participants
e. It controls for unmeasured patient factors and estimates effect of seizures and ASMs for one person

### Answer: e. It controls for unmeasured patient factors and estimates effect of seizures and ASMs for one person

#### CRediT author statement Conceptualization

Samuel W. Terman

## Data curation

Amy S. Kim, Genevieve Rudy, Robert Cashman, Mollie Meador, Aisha Khan, Charlotte Emily Ryan, Aasma Hossain, Jocelyn Ra, Michele Soltsov, Nathalie Mejia, Daniel Mysliwiec

## Formal analysis

Samuel W. Terman **Funding acquisition:** Samuel W. Terman **Investigation:** Samuel W. Terman **Methodology:** Samuel W. Terman

## Supervision

Samuel W. Terman, James F. Burke, Roland Thijs, Colin A Ellis, Palak S Patel, David W. Hutton, Susanna S. O’Kula

**Writing – original draft:** Amy S. Kim, Samuel W. Terman

Writing – review & editing: All

## Supporting information

survey final SEIN dutch

survey final UM

## Data Availability

Anonymized, deidentified survey data and focus group transcripts may be shared upon request with any required data use agreements.

## Acknowledgements

None.

## Transcripts are available upon request after completion of any necessary data use agreements

This work was funded by National Institutes of Health (National Institute on Aging) K23 AG081463.

None of the authors have any relevant conflicts of interest to disclose. Dr. Terman has been a paid consultant for Jazz Pharmaceuticals and is currently a paid consultant for Xenon Pharmaceuticals for unrelated work.

We confirm that we have read the Journal’s position on issues involved in ethical publication and affirm that this report is consistent with those guidelines.

This study was approved by each site’s Institutional Review Board: University of Michigan (HUM00209220), State University of New York (2018295), John F Kennedy University (IORG0006764), University of Pennsylvania (#858185), Stichting Epilepsie Instellingen Nederland (Protocol number 25-113/DB official approval by the Medical Research Ethics Committee NedMec was not required under the WMO [Medical Research Involving Human Subjects Act]). Each respondent completed written, electronic informed consent.

## Study context and implications

**Existing evidence and unresolved question:**

• Guidelines suggest ASM withdrawal after a period of seizure freedom, but little is known about how patients weigh burden of treatment against seizure recurrence. Previous studies have not quantified trade-offs of seizures versus medicines or how it varies between patients.

• Earlier utility studies mostly compared different patients in their health states, which could be a confounding variable as patients may have different treatment experiences. Results will inform future decision analytic models.

## Contribution of this study

• On average, seizures reduced value of 10 years of life by 2.9 years and ASMs by 0.4 years, which suggests that recurrence risk outweighs medication burden.

• Responses varied widely. Seizure and ASM disutilities were weakly correlated. 77% of participants reported seizure disutility with ASMs and 46% reported ASM disutility with seizures.

• This study used a one-time survey asking about hypothetical states. The results will inform future decision analytical modeling.

## Clinical implications and remaining uncertainty

• Clinicians could reasonably conclude that seizure-free patients may view seizure recurrence more negatively than ASM continuation. However, as individual views differ widely, seizure and ASM burden should be explored separately in each patient.

• These findings do not justify change in practice or who should consider ASM withdrawal should be explored further. Rather, these responses will inform decision analytic modeling that weighs ASM burden against seizure recurrence in different patient groups. Further research is needed to confirm decision-making outcomes.

---

**Supplemental Figure 1:**
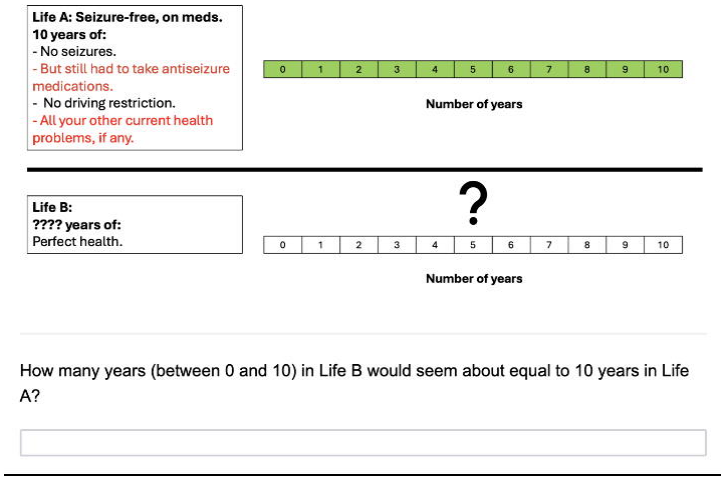
Example screenshot of a time trade-off question.

**Supplemental Figure 2:**
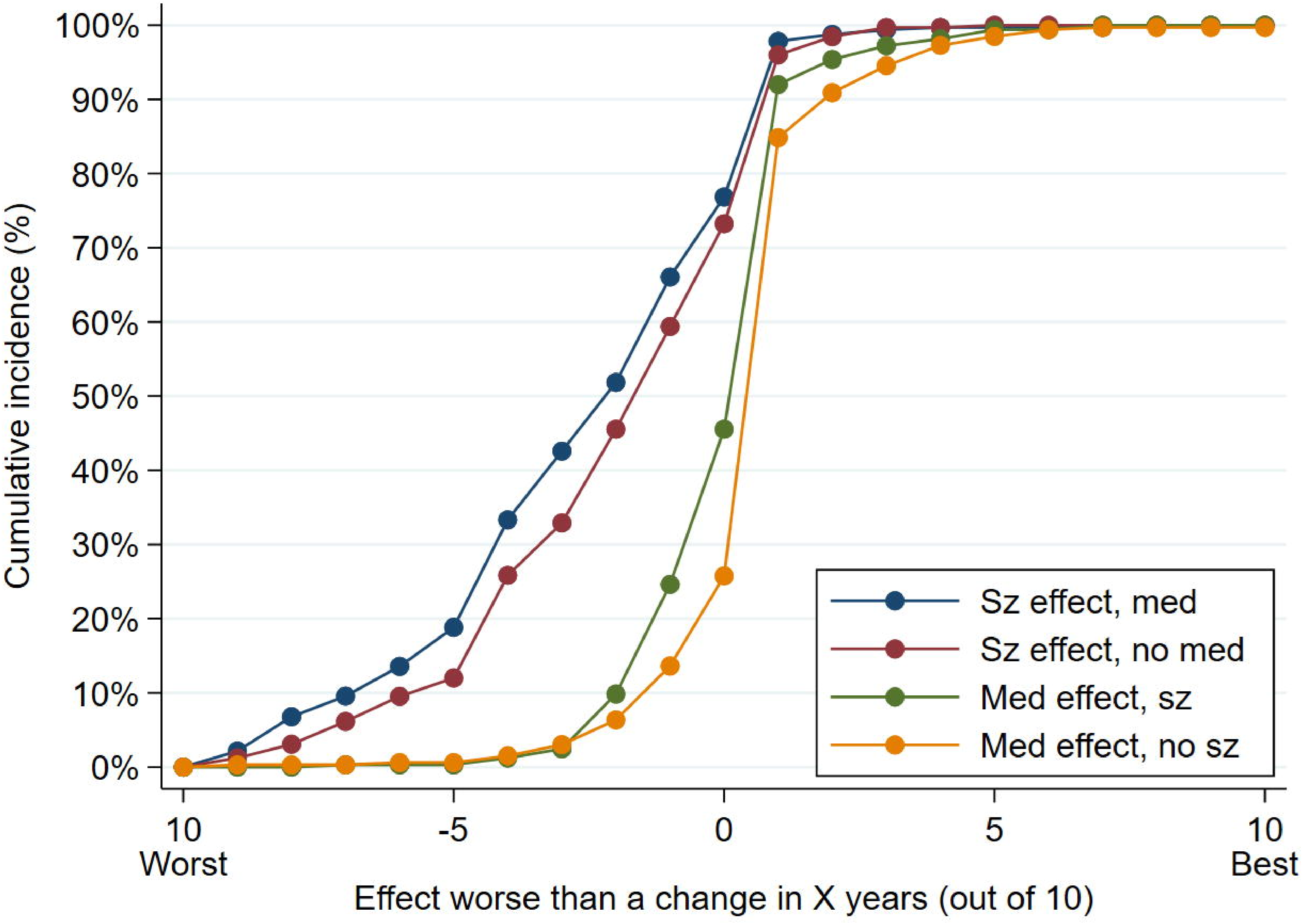
Cumulative responses of seizure and medication disutilities. An example interpretation would be: Among “non-seizure” states (orange plot), 26% of respondents rated ASM states as worse than non-ASM states, 14% by at least 1 year out of 10, 6% by at least 2 years out of 10, and 3% by at least 3 years out of 10, etc.

**Supplemental Figure 3:**
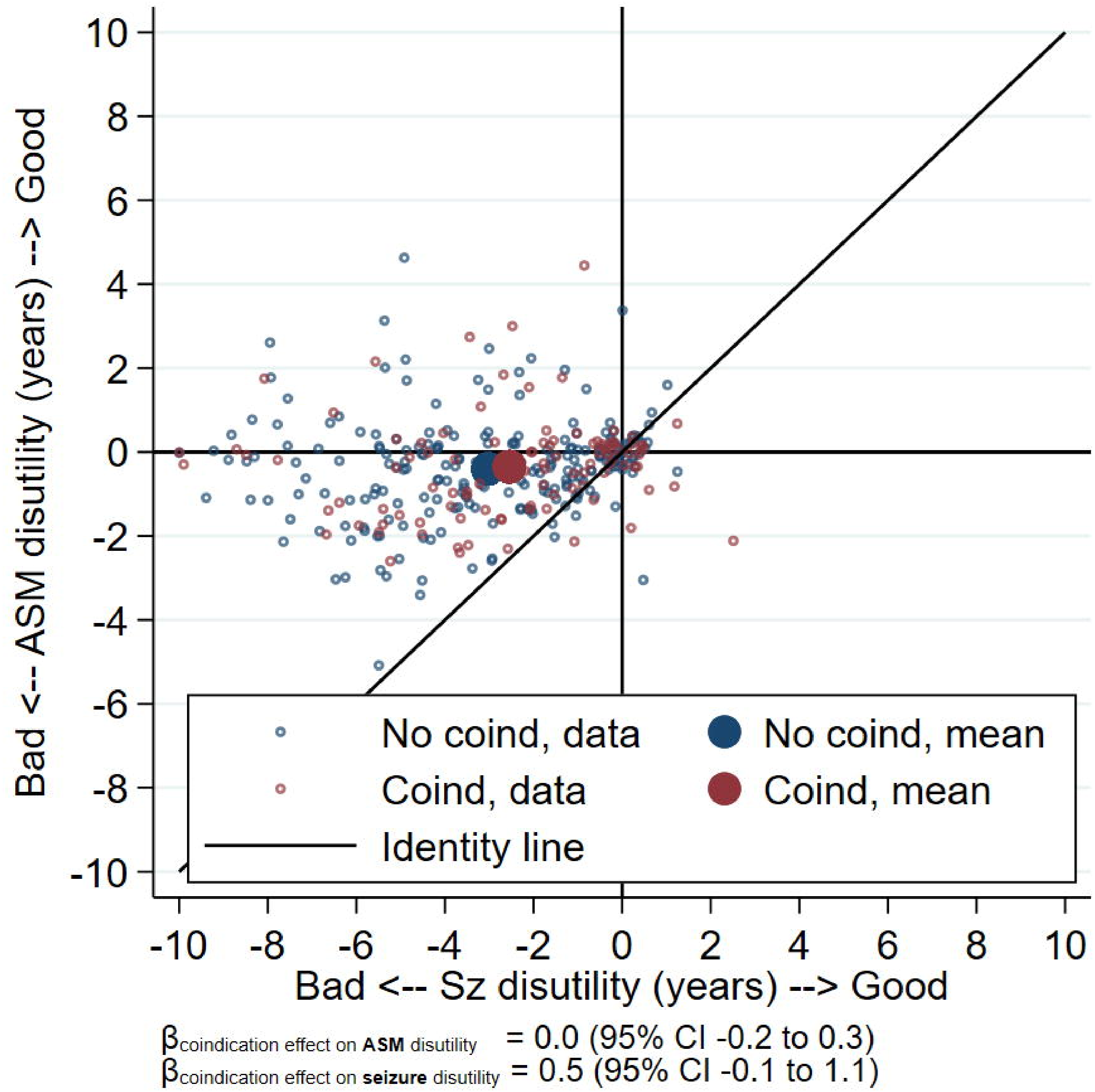
Disutilities stratified by presence of any antiseizure medication coindication.

**Supplemental Figure 4:**
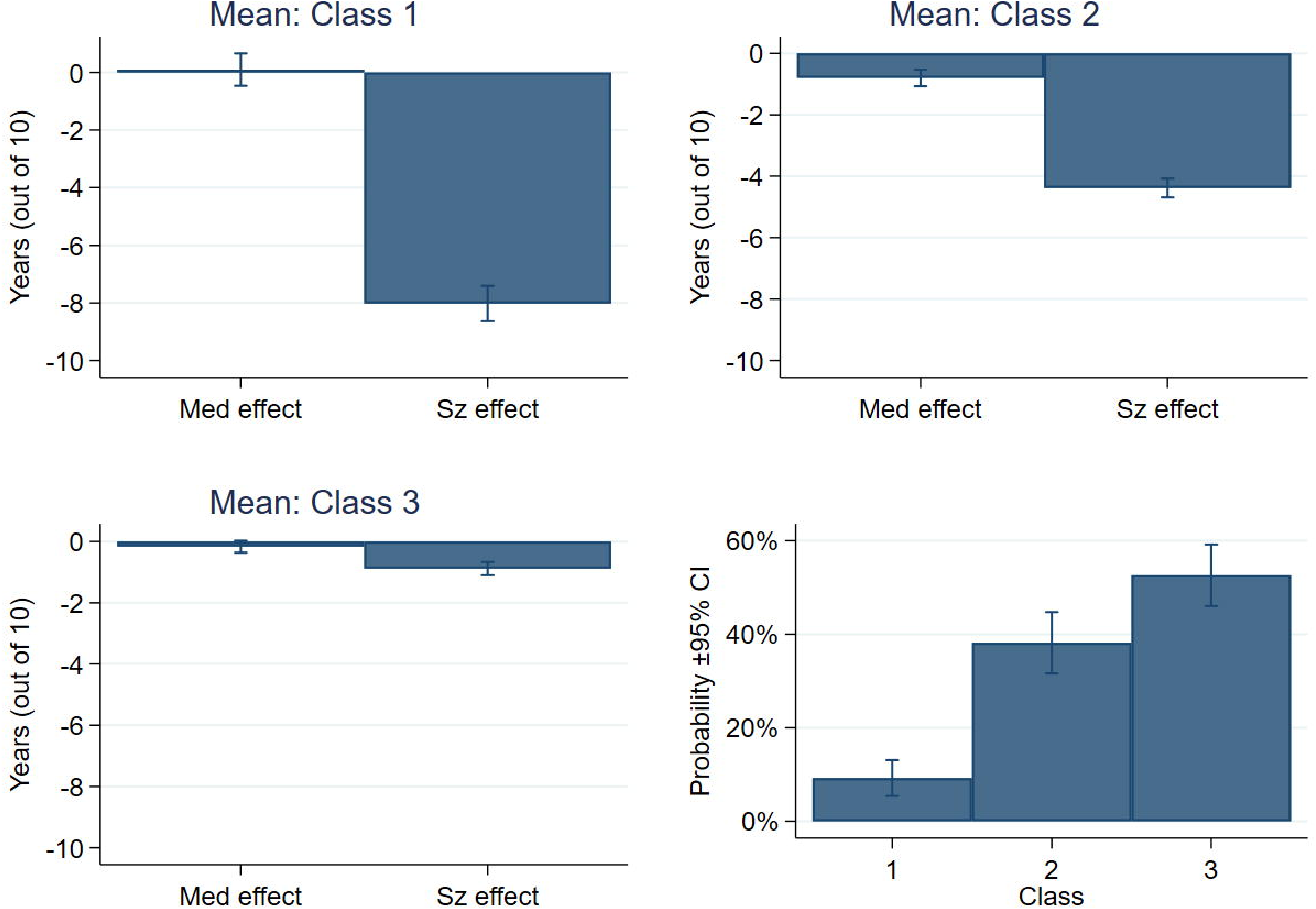
Latent class analysis.

**Supplemental Figure 5:**
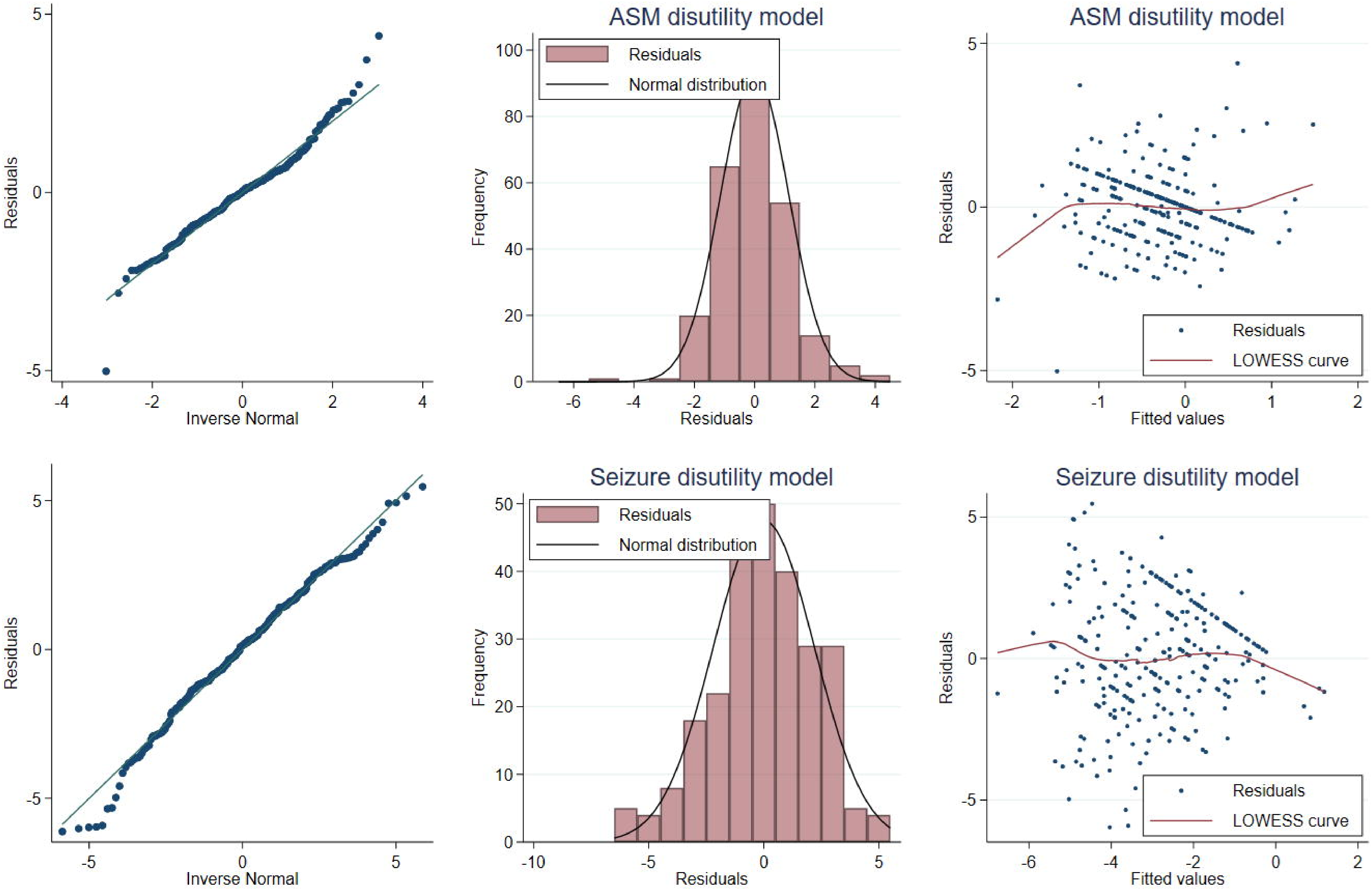
Linear regression assumption checking for disutility models. Each datapoint is an observation. Up to four observations exist per respondent, with cluster robust standard errors to address dependence. Residuals appear approximately normally distributed, with limited trend in residuals across most of the data space. The left plot is a QQ plot, in which a straight line with slope of 1 indicates that the data would perfectly fit a normal distribution.

