## Supplemental Tables for "Determinants of quality of life in patients with well-controlled epilepsy: disutilities of antiseizure medications versus seizures"

**Supplemental Table 1**: Patient flowchart.

|  | **Stage** | **US** | **SEIN** | **Total** |
| --- | --- | --- | --- | --- |
|  | Adults screened | 2,664 | ? | ? |
|  | Able to determine if epilepsy diagnosis | 2,659 | ? | ? |
|  | Epilepsy | 2,383 | ? | ? |
|  | Able to determine years seizure-free | 2,357 | ? | ? |
|  | Seizure-free ≥1 year (eligible) | 930 | 77 | 1,007 |
|  | Allowed to analyze their data further* | 930 | 76 | 1,006 |
|  | Reported at least 1 TTO question | 265 | 71 | 336 |
|  | Reported all 4 TTO questions | 261 | 61 | 321 |

*US sites were all IRB-approved to share and analyze deidentified data from all screened patients to evaluate selection sample sizes. However, the IRB at SEIN did not allow international data sharing of patients who did not meet inclusion criteria, thus the “?”’s in this table. Additionally, the SEIN IRB required that further data analysis was permitted only if patients returned written, signed informed consent. There was one eligible patient who did not return their consent form, thus the sample size decreased from 77 to 76.

**Supplemental Table 2**: Utility distributions. Each value can range from 0 (as bad as death) to 10 (as good as perfect health).

| **Seizures** | **ASM** | **N** | **Min** | **1%**  **ile** | **10%**  **ile** | **25^th^ %ile** | **50^th^ %ile** | **Mean** | **75^th^ %ile** | **90^th^ %ile** | **99^th^ %ile** | **Max** |
| --- | --- | --- | --- | --- | --- | --- | --- | --- | --- | --- | --- | --- |
| No | No | 335 | 0 | 1.0 | 6.0 | 9.0 | 10.0 | 8.9 | 10.0 | 10.0 | 10.0 | 10.0 |
| No | Yes | 330 | 0 | 1.0 | 6.0 | 8.0 | 10.0 | 8.8 | 10.0 | 10.0 | 10.0 | 10.0 |
| Yes | No | 326 | 0 | 0.0 | 1.0 | 5.0 | 7.0 | 6.3 | 9.0 | 10.0 | 10.0 | 10.0 |
| Yes | Yes | 328 | 0 | 0.0 | 1.0 | 3.0 | 5.0 | 5.6 | 8.0 | 10.0 | 10.0 | 10.0 |

**Supplemental Table 3**: Disutility distributions. Disutilities could in theory range from -10 (worst possible, as if going from 10 years in perfect health to immediate death) to +10 (best possible, as if saving someone from immediate death and instead living 10 years in perfect health).

| **Effect of** | **Among what states** | **N** | **Min** | **1%**  **ile** | **10%**  **ile** | **25^th^ %ile** | **50^th^ %ile** | **Mean** | **75^th^ %ile** | **90^th^ %ile** | **99^th^ %ile** | **Max** |
| --- | --- | --- | --- | --- | --- | --- | --- | --- | --- | --- | --- | --- |
| Med | No sz | 330 | -10.0 | -5.0 | -2.0 | -0.5 | 0.0 | -0.2 | 0.0 | 1.0 | 5.0 | 10.0 |
| Med | Sz | 325 | -8.0 | -5.0 | -2.0 | -1.0 | 0.0 | -0.6 | 0.0 | 0.0 | 4.0 | 6.0 |
| Sz | No med | 325 | -10.0 | -10.0 | -6.0 | -4.5 | -2.0 | -2.6 | 0.0 | 0.0 | 2.0 | 4.0 |
| Sz | Med | 324 | -10.0 | -10.0 | -7.0 | -5.0 | -3.0 | -3.1 | -1.0 | 0.0 | 2.0 | 7.0 |

**Supplemental Table 4**: Latent Class Analysis Akaike’s and Bayesian Information Criteria (AIC and BIC). The bolded line indicates the solution with the lowest BIC.

| **Number of classes** | **AIC** | **BIC** |
| --- | --- | --- |
| 1 | 2644 | 2659 |
| 2 | 2617 | 2643 |
| **3** | **2574** | **2613** |
| 4 | 2580 | 2630 |

**Supplemental Table 5**: Disutilities (95% confidence interval) after applying inverse probability of selection weighting (IPSW).

| **Interaction** | **Disutility** | **Main (N=335)** | **IPSW (N=332)** |
| --- | --- | --- | --- |
| **Model with only terms for ASM and seizure states** | | | |
| None | ASM | -0.4 (-0.5—0.3) | -0.4 (-0.5—0.2) |
| None | Seizure | -2.9 (-3.2—2.6) | -3.0 (-3.3—2.7) |
| **Model with only terms for ASM and seizure states plus their interaction** | | | |
| Amongst non-seizure states | ASM | -0.2 (-0.3-0.0) | -0.1 (-0.3—0.1) |
| Amongst seizure states | ASM | -0.6 (0.8—0.5) | -0.6 (-0.8—0.4) |
| Amongst non-ASM states | Seizure | -2.6 (-2.9—2.3) | -2.8 (-3.1—2.4) |
| Amongst ASM states | Seizure | -3.1 (-3.4—2.8) | -3.2 (-3.6—2.9) |

**Supplemental Table 6**: Tabulation of positive antiseizure medication (ASM) and seizure disutilities amongst patients **without** a noted ASM coindication. A positive disutility (>0) refers to a more favorable response to states with versus without an ASM, or else states with versus without seizures. Positive disutilities generally would not be expected, unless for example the patient was taking an ASM for a non-seizure coindication (excluded from this Table) or the patient benefited from the “sick” role regarding seizures. In total, 40/233 (17%) of respondents provided any answers with unexpected direction of effects.

|  |  | **ASM disutility** | |  |
| --- | --- | --- | --- | --- |
|  |  | ≤0 (expected) | >0 (not expected) | Total |
| **Seizure disutility** | ≤0 (expected) | 193 | 32 | 225 |
|  | >0 (not expected) | 4 | 4 | 8 |
|  | Total | 197 | 36 | 233 |

**Supplemental Table 7**: Disutility distributions after excluding “positive” responses. Disutilities could in theory range from -10 (worst possible, as if going from 10 years in perfect health to immediate death) to +10 (best possible, as if saving someone from immediate death and instead living 10 years in perfect health). However, we would have expected seizures to detract from quality of life (negative responses), despite X (X%) of respondents giving a positive response. And we would have expected ASMs to detract from quality of life, controlling for seizures between states. We therefore display this sensitivity analysis excluding “positive” responses.

| **Effect of** | **Among what states** | **N** | **Min** | **1%**  **ile** | **10%**  **ile** | **25^th^ %ile** | **50^th^ %ile** | **Mean** | **75^th^ %ile** | **90^th^ %ile** | **99^th^ %ile** | **Max** |
| --- | --- | --- | --- | --- | --- | --- | --- | --- | --- | --- | --- | --- |
| Med | No sz | 310 | -10.0 | -5.0 | -2.0 | -1.0 | 0.0 | -0.6 | 0.0 | 0.0 | 0.0 | 0.0 |
| Med | Sz | 298 | -8.0 | -5.0 | -3.0 | -2.0 | 0.0 | -0.9 | 0.0 | 0.0 | 0.0 | 0.0 |
| Sz | No med | 312 | -10.0 | -10.0 | -6.0 | -5.0 | -2.0 | -2.8 | -0.5 | 0.0 | 0.0 | 0.0 |
| Sz | Med | 316 | -10.0 | -10.0 | -7.0 | -5.0 | -3.0 | -3.3 | -1.0 | 0.0 | 0.0 | 0.0 |

**Supplemental Table 8**: Multivariable regression predicting disutilities (Dis.) of antiseizure medications and seizures after excluding “positive” responses. Disutilities are scaled to range maximally from -10 to +10 years. CI = 95% confidence interval.

|  | **Antiseizure medication** | | **Seizure** | |
| --- | --- | --- | --- | --- |
| **N responders** | 216/305 (71%) | | 253/305 (83%) | |
| **Variable** | **Dis.** | **CI** | **Dis.** | **CI** |
| Site (Ref=UM) |  |  |  |  |
| JFK | -0.5 | -1.0-0.1 | -1.1 | -2.3-0.1 |
| Penn | -0.2 | -0.5-0.2 | **-1.6** | **-2.4--0.7** |
| SEIN | 0.3 | -0.3-0.9 | -0.1 | -1.6-1.3 |
| SUNY | **-0.6** | **-1.2--0.0** | **-2.2** | **-3.6--0.9** |
| Surrogate | -0.0 | -0.6-0.5 | 1.0 | -0.2-2.3 |
| Age (per decade) | **0.2** | **0.1-0.3** | 0.2 | -0.1-0.4 |
| Female sex | -0.1 | -0.3-0.2 | **0.8** | **0.1-1.5** |
| White | -0.2 | -0.5-0.2 | 0.3 | -0.5-1.1 |
| Hispanic/Latino | -0.1 | -0.8-0.5 | 0.6 | -0.8-2.0 |
| Charlson | -0.0 | -0.1-0.1 | -0.2 | -0.4-0.0 |
| Impair. aware. | 0.0 | -0.4-0.4 | -0.4 | -1.3-0.6 |
| Motor seizures | **0.5** | **0.1-0.9** | -0.0 | -1.0-1.0 |
| Focal | 0.0 | -0.3-0.4 | -0.3 | -1.1-0.5 |
| Status epilepticus | 0.1 | -0.3-0.5 | **1.4** | **0.3-2.4** |
| Self-lim. syndrome | 0.0 | -0.6-0.7 | 0.5 | -1.0-2.1 |
| PNES | -0.1 | -0.8-0.6 | -0.9 | -2.5-0.8 |
| Years seizures | 0.0 | -0.0-0.0 | 0.0 | -0.0-0.0 |
| Years seizure-free | -0.0 | -0.0-0.0 | 0.0 | -0.0-0.1 |
| At least 10 seizures | 0.2 | -0.2-0.5 | 0.1 | -0.7-0.8 |
| PIES seizure | 0.2 | -0.1-0.5 | 0.1 | -0.6-0.7 |
| ASM burden | -0.1 | -0.3-0.1 | -0.4 | -0.9-0.1 |
| ASM approp. | 0.1 | -0.1-0.3 | **0.6** | **0.2-1.0** |
| Brain resect., other | -0.1 | -0.6-0.4 | -0.3 | -1.5-0.9 |
| Refr. epi intervent. | 0.0 | -0.5-0.6 | 0.8 | -0.6-2.2 |
| Family history | -0.2 | -0.5-0.1 | 0.3 | -0.5-1.1 |
| Febrile seizures | 0.2 | -0.4-0.7 | -0.3 | -1.6-0.9 |
| Develop. delay | 0.1 | -0.4-0.6 | 0.5 | -0.7-1.6 |
| Epileptiform EEG |  |  |  |  |
| Yes | 0.3 | -0.0-0.6 | 0.7 | -0.0-1.4 |
| Not performed | 0.2 | -0.7-1.0 | 0.4 | -1.4-2.2 |
| Unknown etiology | 0.0 | -0.3-0.3 | 0.6 | -0.2-1.3 |
| Motor exam abn. | **0.7** | **0.1-1.2** | -0.7 | -2.2-0.9 |
| Prior disc. attempt | -0.1 | -0.5-0.2 | -0.1 | -0.9-0.8 |
| First-gen ASM | 0.0 | -0.4-0.4 | 0.9 | -0.0-1.8 |
| # current ASMs | -0.2 | -0.4-0.1 | -0.3 | -0.9-0.2 |
| # past ASMs | -0.0 | -0.1-0.1 | -0.1 | -0.4-0.1 |
| ASM coindication | **0.3** | **0.0-0.6** | 0.6 | -0.2-1.3 |
| Epileptologist | 0.1 | -0.4-0.6 | 0.3 | -0.8-1.4 |
| Education |  |  |  |  |
| HS | **0.7** | **0.1-1.3** | -0.4 | -1.8-0.9 |
| > HS | 0.5 | -0.1-1.1 | -0.5 | -1.9-0.8 |
| Health status |  |  |  |  |
| Good | -0.0 | -0.4-0.3 | -0.4 | -1.2-0.4 |
| VG/Exc. | **-0.6** | **-1.1--0.2** | -0.5 | -1.5-0.6 |
| Driver’s license | -0.0 | -0.5-0.4 | -0.2 | -1.2-0.8 |
| Lives alone | -0.1 | -0.6-0.3 | -0.1 | -1.1-0.9 |
| Hard to pay bills |  |  |  |  |
| Somewhat | 0.0 | -0.4-0.4 | 0.2 | -0.7-1.2 |
| Very | 0.2 | -0.3-0.8 | 0.1 | -1.1-1.4 |
| Anxiety | 0.0 | -0.1-0.2 | 0.1 | -0.3-0.4 |
| Depression | -0.1 | -0.2-0.1 | -0.3 | -0.6-0.1 |
| Cog. dysfunction | -0.1 | -0.2-0.1 | 0.3 | -0.0-0.6 |
| Med maximizer | **0.1** | **0.0-0.2** | 0.2 | -0.0-0.4 |
| Risk taking | -0.0 | -0.1-0.0 | 0.1 | -0.0-0.2 |
