## Supplementary material for "Determinants of quality of life in patients with well-controlled epilepsy: disutilities of antiseizure medications versus seizures": survey final UM

University of Michigan

Consent To Be Part Of A Research Study

#### Name of Study and Researchers

**Title of Project:** Patient and provider views about antiseizure medication decisions

**Principal Investigator:** Samuel W Terman, MD MS

#### GENERAL Information

We’re doing a study to learn about how people with epilepsy view their antiseizure medications, how you would think through the decision whether to remain on medications long-term versus stopping medications after a period of seizure-freedom, and how patient-doctor conversations could be improved. We’d appreciate if patients like you would be willing to complete a ~45-minute survey.

To thank you for time, we would send you $20 for completing the survey.

If you are willing, after this survey, we would ask you to fill out a second follow-up survey in a couple weeks, but this would just be 5-minutes long, for another $5.

Participating in research is voluntary and does not affect your medical care. You can skip any questions that you don’t want to answer, whatever the reason, and you don’t have to tell us why.

The primary risk of study participation is the unlikely but possible chance of loss of confidentiality of the information you provide in your survey. To keep your information confidential, we will store all of your answers securely on a password-protected UM research server. We will label your information with a code name rather than details which could identify you and which will be stored in separate files from your medical record. We plan to publish what we learn from this study, but we won’t include any personal information that could reveal who answered the survey.

Answering our survey won’t benefit you directly. Though, we hope what we learn will help other people in the future. Our study team will not enter any survey information you provide into your medical record.

With appropriate permissions, your collected information may also be shared with other researchers, here, around the world, and with companies. Your identifiable private information may be stripped of identifiers and used for future research studies or distributed to another researcher for future research studies without additional informed consent. Research can lead to new discoveries, such as new tests, drugs, or devices. Researchers, their organizations, and other entities, including companies, may potentially benefit from the use of the data or discoveries. You will not have rights to these discoveries or any proceeds from them.

#### AUTHORIZATION TO RELEASE PROTECTED HEALTH INFORMATION

Signing this form gives the researchers your permission to obtain, use, and share information about you for this study, and is required in order for you to take part in the study. Your permission expires at the end of the study, unless you cancel it sooner. You may cancel your permission at any time by contacting the researchers listed below (under Contact Information).

Collecting health information from your chart enables us to overall describe the types of patients that we are collecting data from in scientific publications that would follow from this work. Such information might include:

- Hospital/doctor’s office records, including test results (EEGs, MRIs, etc.)
- All records relating to your condition, the treatment you have received, and your response to the treatment
- Demographic information
- Personal identifiers
- Mental health records

It’s possible that the researchers or others will need access to information about you during or after this study. For example:

- The researchers may need the information to make sure you can take part in the study.
- The University of Michigan or a government agency may need the information to make sure that the study is done in a safe and proper manner.
- To receive payments for taking part in this study, the University of Michigan accounting department may need your name, address, Social Security number, payment amount, and related information for tax reporting purposes.

The results of this study could be published in an article but would not include any information that would let others know who you are.

As long as your information is kept within the University of Michigan Health System, it is protected by the Health System’s privacy policies. For more information see <http://www.med.umich.edu/hipaa/npp.htm>. Note that once your information has been shared with others, it may no longer be protected by the privacy regulations of the federal Health Insurance Portability and Accountability Act of 1996 (HIPAA).

#### Contact Information

### To find out more about the study, to ask a question or express a concern about the study, or to talk about any problems you may have as a study subject, you may contact:

Principal Investigator: Samuel Waller Terman

Mailing Address: Taubman 1^st^ Floor Reception C, 1500 E Medical Center Drive SPC 5316, Ann Arbor, MI

Telephone: 734 936 9020

Email: sterman@umich.edu

**You may also express a concern about a study by contacting the Institutional Review Board:**

University of Michigan Medical School Institutional Review Board (IRBMED)

2800 Plymouth Road

Building 520, Room 3214

Ann Arbor, MI 48109-2800
734-763-4768

E-mail: [irbmed@umich.edu](mailto:irbmed@umich.edu)

If you are concerned about a possible violation of your privacy or concerned about a study, you may contact the University of Michigan Health System Compliance Help Line at 1-866-990-0111.

Do you consent to participating in this research study?

[ ] Yes, I am 18 or older, consent to participate and all my questions have been answered or I did not have any questions.

[ ] Yes, I am 18 or older, am the legal representative of the subject and all my questions have been answered or I did not have any questions.

I am the subject’s:	[ ] Parent

[ ] Spouse

[ ] Child

[ ] Sibling

[ ] Other legal guardian/representative

[ ] No, I do not wish to participate, and I understand there is no penalty for not participating.

**RedcapID: ____________________**

**Thank you for participating in our study. We will ask you different types of questions to understand what you think about seizures and antiseizure medications.**

**Circle an answer between 1-7.**

Think of anything you don’t like about taking antiseizure medications.

*Examples: side effects, cost, getting refills, remembering doses, labwork.*

**How much are you bothered by taking antiseizure medications?** If you don’t currently take antiseizure medications, think back to when you were.

| Not at all bothered | | |  | |  |  | |  |  | |  |  | | Extremely bothered | | |
| --- | --- | --- | --- | --- | --- | --- | --- | --- | --- | --- | --- | --- | --- | --- | --- | --- |
| 1 | 2 | | | 3 | | | 4 | | | 5 | | | 6 | | | 7 |

Typically, a person is not allowed to drive for a period after a seizure depending on laws in your state. Also, people may be told not to drive at first, after stopping antiseizure medication.

**How bad would it be if you couldn’t drive for a few months?** This question is JUST about the driving restriction. If you wouldn’t drive anyways, answer “Not at all bad.”

| Not at all  bad | | |  | |  |  | |  |  | |  |  | | Extremely  bad | | |
| --- | --- | --- | --- | --- | --- | --- | --- | --- | --- | --- | --- | --- | --- | --- | --- | --- |
| 1 | 2 | | | 3 | | | 4 | | | 5 | | | 6 | | | 7 |

Think about the **worst** seizure you’ve ever had and any problems that it caused you.

*Examples: injuries, trips to the hospital, social problems, driving restrictions.*

**How bad would it be if you had another one of those seizures, if you couldn’t drive for a few months afterwards?** This question is about BOTH the seizure PLUS the driving restriction.

| Not at all  bad | | |  | |  |  | |  |  | |  |  | | Extremely  bad | | |
| --- | --- | --- | --- | --- | --- | --- | --- | --- | --- | --- | --- | --- | --- | --- | --- | --- |
| 1 | 2 | | | 3 | | | 4 | | | 5 | | | 6 | | | 7 |

Now instead think about your **most recent** seizure.

**How bad would it be if you had another one of those, also if you couldn’t drive for a few months afterwards?** This question is about BOTH the seizure PLUS the driving restriction.

| Not at all  bad | | |  | |  |  | |  |  | |  |  | | Extremely  bad | | |
| --- | --- | --- | --- | --- | --- | --- | --- | --- | --- | --- | --- | --- | --- | --- | --- | --- |
| 1 | 2 | | | 3 | | | 4 | | | 5 | | | 6 | | | 7 |

Sometimes a person might feel that their medications are helping in some ways but causing problems in other ways.

**Do you think your antiseizure medications are doing more good or more bad?**

| All  good | | |  | |  |  | |  |  | |  |  | | All  bad | | |
| --- | --- | --- | --- | --- | --- | --- | --- | --- | --- | --- | --- | --- | --- | --- | --- | --- |
| 1 | 2 | | | 3 | | | 4 | | | 5 | | | 6 | | | 7 |

**Would you rather…**

| …have a bit  LOWER seizure risk but have to take antiseizure medication. | | |  | |  |  | |  |  | |  |  | …have a bit  HIGHER seizure risk but NOT have to take antiseizure medication. | | | |
| --- | --- | --- | --- | --- | --- | --- | --- | --- | --- | --- | --- | --- | --- | --- | --- | --- |
| 1 | 2 | | | 3 | | | 4 | | | 5 | | | | 6 | | 7 |

Now, here is a different type of question to help us understand your priorities.

**For each group of 4 items, tell me:**

1) Which would be the **least** concerning?

2) Which would be the **most** concerning?

We aren’t asking whether any given choice applies to your current situation. Rather, we are asking about which one you would consider to be the least and which one you would consider to be the most concerning out of each group of 4 choices, if each choice was true today.

The items will get repeatedly shuffled 13 times, on purpose, so each comparison will be slightly different. Let’s begin.

| **Question 1/13** | **Least concerning** | **Most concerning** |
| --- | --- | --- |
| Thinking/memory difficulty |  |  |
| 50 in 100 (50%) chance of a seizure in the next year |  |  |
| No driving for 12 months |  |  |
| 20 in 100 (20%) chance of a seizure in the next year |  |  |

| **Question 2/13** | **Least concerning** | **Most concerning** |
| --- | --- | --- |
| No driving for 12 months |  |  |
| Taking antiseizure medication twice daily |  |  |
| 1 in 100 (1%) chance of a seizure in the next year |  |  |
| $50/month medication cost |  |  |

| **Question 3/13** | **Least concerning** | **Most concerning** |
| --- | --- | --- |
| Mood changes |  |  |
| No driving for 12 months |  |  |
| $10/month medication cost |  |  |
| 20 in 100 (20%) chance of a seizure in the next year |  |  |

| **Question 4/13** | **Least concerning** | **Most concerning** |
| --- | --- | --- |
| No driving for 3 months |  |  |
| Sleepiness |  |  |
| Imbalance/dizziness |  |  |
| No driving for 12 months |  |  |

| **Question 5/13** | **Least concerning** | **Most concerning** |
| --- | --- | --- |
| Taking antiseizure medication twice daily |  |  |
| 5 in 100 (5%) chance of a seizure in the next year |  |  |
| Thinking/memory difficulty |  |  |
| No driving for 3 months |  |  |

| **Question 6/13** | **Least concerning** | **Most concerning** |
| --- | --- | --- |
| Sleepiness |  |  |
| 20 in 100 (20%) chance of a seizure in the next year |  |  |
| 5 in 100 (5%) chance of a seizure in the next year |  |  |
| 1 in 100 (1%) chance of a seizure in the next year |  |  |

| **Question 7/13** | **Least concerning** | **Most concerning** |
| --- | --- | --- |
| 50 in 100 (50%) chance of a seizure in the next year |  |  |
| Mood changes |  |  |
| Taking antiseizure medication twice daily |  |  |
| Sleepiness |  |  |

| **Question 8/13** | **Least concerning** | **Most concerning** |
| --- | --- | --- |
| 20 in 100 (20%) chance of a seizure in the next year |  |  |
| No driving for 3 months |  |  |
| $50/month medication cost |  |  |
| Mood changes |  |  |

| **Question 9/13** | **Least concerning** | **Most concerning** |
| --- | --- | --- |
| $50/month medication cost |  |  |
| Thinking/memory difficulty |  |  |
| Sleepiness |  |  |
| $10/month medication cost |  |  |

| **Question 10/13** | **Least concerning** | **Most concerning** |
| --- | --- | --- |
| $10/month medication cost |  |  |
| Imbalance/dizziness |  |  |
| 20 in 100 (20%) chance of a seizure in the next year |  |  |
| Taking antiseizure medication twice daily |  |  |

| **Question 11/13** | **Least concerning** | **Most concerning** |
| --- | --- | --- |
| Imbalance/dizziness |  |  |
| 1 in 100 (1%) chance of a seizure in the next year |  |  |
| Mood changes |  |  |
| Thinking/memory difficulty |  |  |

| **Question 12/13** | **Least concerning** | **Most concerning** |
| --- | --- | --- |
| 1 in 100 (1%) chance of a seizure in the next year |  |  |
| $10/month medication cost |  |  |
| No driving for 3 months |  |  |
| 50 in 100 (50%) chance of a seizure in the next year |  |  |

| **Question 13/13** | **Least concerning** | **Most concerning** |
| --- | --- | --- |
| 5 in 100 (5%) chance of a seizure in the next year |  |  |
| $50/month medication cost |  |  |
| 50 in 100 (50%) chance of a seizure in the next year |  |  |
| Imbalance/dizziness |  |  |

**How much do you agree with the following? Please place an X in each row with your answer.**

|  | **Strongly disagree** | **Disagree** | **Neither agree nor disagree** | **Agree** | **Strongly agree** |
| --- | --- | --- | --- | --- | --- |
| I spend a lot of money on my antiseizure medicines. |  |  |  |  |  |
| Taking my antiseizure medicines every day is very inconvenient. |  |  |  |  |  |
| I feel that I am taking a large number of antiseizure medications. |  |  |  |  |  |
| I feel that my antiseizure medicines are a burden to me. |  |  |  |  |  |
| Sometimes I think I take too many medicines in general. |  |  |  |  |  |
| I feel that I may be taking one or more antiseizure medicines that I no longer need. |  |  |  |  |  |
| I would like to try stopping one of my antiseizure medicines to see how I feel without it. |  |  |  |  |  |
| I would like my doctor to reduce the dose of one or more of my antiseizure medicines. |  |  |  |  |  |
| I think one or more of my antiseizure medicines may not be working. |  |  |  |  |  |
| I believe one or more of my antiseizure medicines may be currently giving me side effects. |  |  |  |  |  |
| If my doctor said it was possible, I would be willing to stop one or more of my antiseizure medicines. |  |  |  |  |  |

**Think about a time when you were still having seizures. Mark one answer in each row.**

|  | **Not at all** | **A little** | **Somewhat** | **A lot** | **Very much** |
| --- | --- | --- | --- | --- | --- |
| How severe/intense were your seizures? |  |  |  |  |  |
| How bothersome were your seizures? |  |  |  |  |  |
| How bothersome were the effects after seizures? |  |  |  |  |  |

|  | **Never** | **Rarely** | **Sometimes** | **Often** | **Very often** |
| --- | --- | --- | --- | --- | --- |
| How often would they cause loss of memory or awareness? |  |  |  |  |  |
| How often did you have a useful warning before your seizures? |  |  |  |  |  |
| How often did seizures cause injury (such as head injury, broken bone, shoulder dislocation, chipped tooth, tongue or cheek bites, bad cuts, bruises or burns)? |  |  |  |  |  |
| How often did you have a seizure lasting longer than 30 minutes or one seizures going directly to another for more than 30 minutes? |  |  |  |  |  |

**In the past 3 months (or in the last 3 months when you were still taking medicines, if you no longer take any), how often do you think your antiseizure medicines caused the following? Mark one answer in each row.**

|  | **Never** | **Rarely** | **Sometimes** | **Somewhat often** | **Very often** |
| --- | --- | --- | --- | --- | --- |
| Anger or aggression |  |  |  |  |  |
| Confusion or memory problems |  |  |  |  |  |
| Physical problems such as dizziness, double vision, or stomach upset. |  |  |  |  |  |
| Tiredness or sleepiness. |  |  |  |  |  |
| Disturbed sleep. |  |  |  |  |  |
| Headache. |  |  |  |  |  |
| Other [write-in] ____________ |  |  |  |  |  |
| Other [write-in] ____________ |  |  |  |  |  |
| Other [write-in] ____________ |  |  |  |  |  |

Sometimes antiseizure medications are also used for other health problems. **Do you think your antiseizure medications have been helping you with any of the following?** Circle all that apply.

A. Mood (anxiety, depression, bipolar)
B. Migraine
C. Nerve or muscle/back pain
D. Sleep
E. Tremor
F. Other: ________________
G. Other: ________________
H. Other: ________________

**In the past 3 months, how often have you experienced the following:**

|  | **Never** | **Rarely** | **Sometimes** | **Somewhat often** | **Very often** |
| --- | --- | --- | --- | --- | --- |
| Anxiety |  |  |  |  |  |
| Depression |  |  |  |  |  |
| Thinking or memory problems |  |  |  |  |  |

**In the past 3 months, what was your overall level of pain?**

| None |  |  |  |  | | |  | |  |  | |  |  | |  |  | | Unbearably severe | | |
| --- | --- | --- | --- | --- | --- | --- | --- | --- | --- | --- | --- | --- | --- | --- | --- | --- | --- | --- | --- | --- |
| 0 | 1 | 2 | 3 | 4 | 5 | | | 6 | | | 7 | | | 8 | | | 9 | | | 10 |

Now imagine what life would be like in each of the following 4 scenarios. How would you rank these scenarios from best to worst, if they were true? Just to help you see, we’ve labeled things that might be considered ‘bad’ in red.

| **Scenario** | **Description** | **Rank? 1 (best) to 4 (worst).** |
| --- | --- | --- |
| Seizure-free, off meds. | No seizures.  Not taking antiseizure medications.  Couldn’t drive for 3 months, then can drive after that. |  |
| Seizure-free, on meds. | No seizures.  But still having to take antiseizure medications.  No driving restrictions. |  |
| Seizures, off meds. | Occasional seizures.  Not taking antiseizure medications.  Unable to drive due to seizures. |  |
| Seizures, on meds. | Occasional seizures.  Despite taking antiseizure medications.  Unable to drive due to seizures. |  |

We will come back to those 4 scenarios in a moment.

You probably haven't seen questions like these before and they may be difficult, but here's the idea.

Imagine two possible lives.

Say in "Life A," you knew that you would live 10 years with a particular set of health problems.

Now imagine "Life B," in which you knew that you would live a shorter time, but you'd live in perfect health, not having any health problems or having to take any medications.

For each of those 4 scenarios that I just showed you, I will ask: **How many years living in perfect health (Life B) would seem about equal to 10 years living in each scenario (Life A)**? The idea is that a shorter amount of time in better health might be worth about the same as a longer time in worse health. How much shorter, even if by just a little, tells us how far off you think each scenario is compared with a hypothetical state of perfect health. We know that everyone would rather live longer if given the option, all things equal. But please bear with me in this thought exercise.

So, if Life A seemed not at all bad and seemed pretty close to perfect health, then you might say that 10 years in Life A was worth almost 10 years in perfect health. Your answer might be 9, 9.5, or something very close to 10. You would answer 10 only if you really weren’t bothered at all by your other current health problems and whatever else Life A consists of. Does that make sense?

But if you thought that Life A seemed really bad, then you might say that 10 years in Life A was worth not that much. Your answer might be closer to 0, 1, 2, or 3, for example.

Ok?

Let’s consider one of those scenarios.

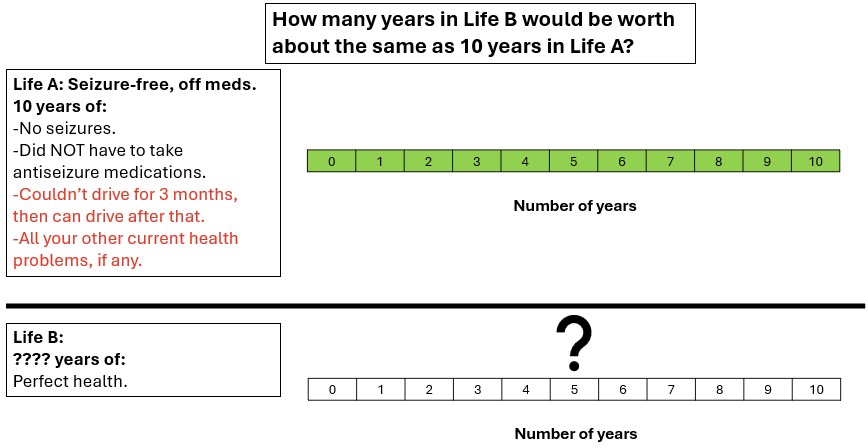

**_____ years in Life B would seem about equal to 10 years in Life A.**

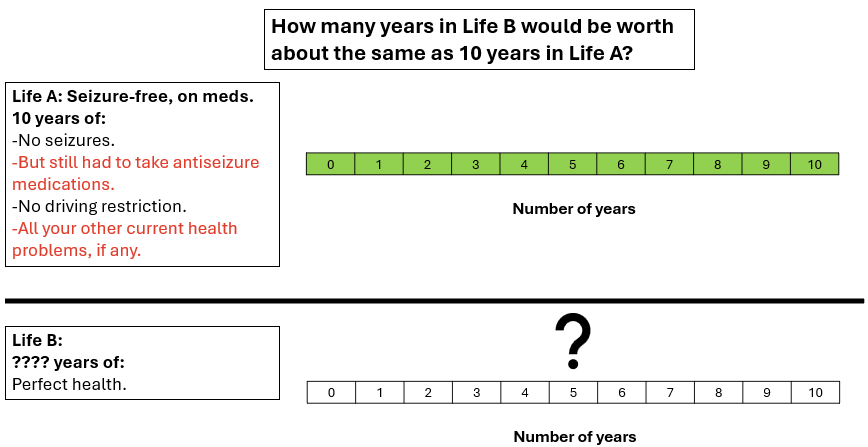

**_____ years in Life B would seem about equal to 10 years in Life A.**

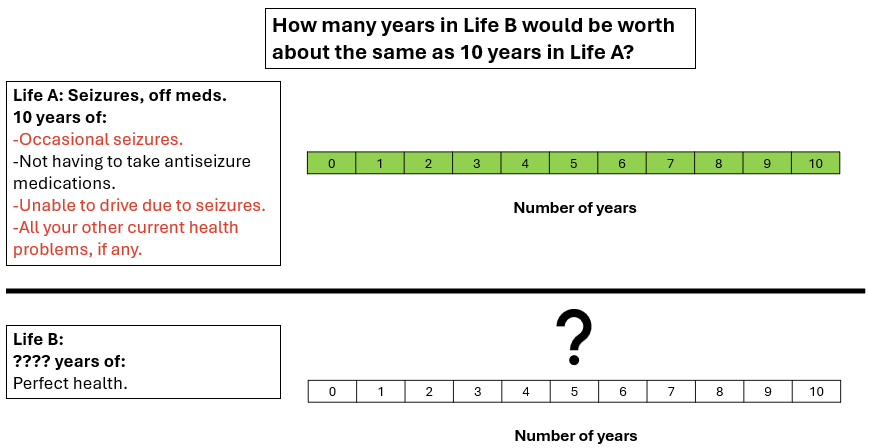
**_____ years in Life B would seem about equal to 10 years in Life A.**

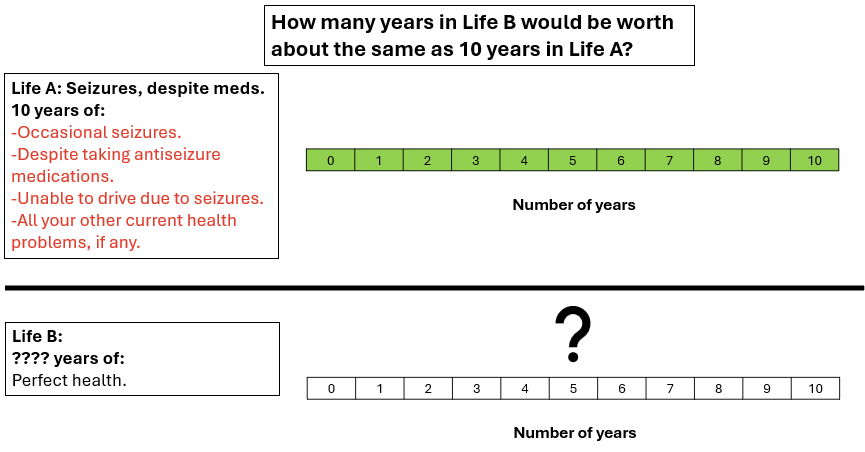
**_____ years in Life B would seem about equal to 10 years in Life A.**

**Here are some final questions about you, then we will be done.**

1. Do you have a current driver’s license?
   A. Yes
   B. No
2. Do you currently work?
   A. Yes
   B. No
3. Are you a caregiver, such as for a child or aging family member?
   A. Yes
   B. No
4. How would you rate your health?
A. Excellent
B. Very good
C. Good
D. Fair
E. Poor
5. What is your highest level of education?
A. Less than high school
B. High school
C. Bachelor’s degree
D. Predoctoral graduate degree (e.g., master’s)
E. Doctoral degree (e.g., MD, PhD)
6. Do you need help bathing or dressing yourself?
   A. Yes
   B. No
7. Do you need help laying out and taking your medications?
   A. Yes
   B. No
8. Do you live by yourself?
   A. Yes
   B. No
9. Would someone be available to help you with daily activities if you needed a caregiver due to medical problems?
   A. Yes
   B. No
10. How hard is it for you to pay for basics like food, housing, medical care, etc.?
    A. Very hard
    B. Somewhat hard
    C. Not hard at all
11. When it’s not clear whether healthcare is necessary, what type of person are you?

| I strongly lean towards **waiting and seeing**. | I lean towards waiting and seeing. | | | | I somewhat lean towards waiting and seeing. | | | | I somewhat lean towards taking action. | | | | I lean towards taking action. | | I strongly lean towards **taking action**. |
| --- | --- | --- | --- | --- | --- | --- | --- | --- | --- | --- | --- | --- | --- | --- | --- |
| 1 | 2 | | | | 3 | | | | 4 | | | | 5 | | 6 |

12. Are you generally a person who is…

| …not at all willing to take risks. | | | | |  | | | | | | | | | | | | | …very willing to take risks. | | | | | |
| --- | --- | --- | --- | --- | --- | --- | --- | --- | --- | --- | --- | --- | --- | --- | --- | --- | --- | --- | --- | --- | --- | --- | --- |
| 0 | 1 | | 2 | 3 | | | 4 | | | 5 | | | 6 | | | 7 | | | 8 | | 9 | | 10 |

13. What do you think the chance of another seizure might be in the next year if you didn’t take any antiseizure medications?

________ [a number between 0% - 100%]

**Thank you! The survey is now complete.**
